# gamlssTFCE: Tailored distributional regression of spatially-interdependent electrophysiological measures

**DOI:** 10.64898/2026.12.15.26370551

**Authors:** Gabriel R. Palma, John Ferguson, Roisin McMackin

## Abstract

Neighbouring sensors in dense electroencephalography or magnetoencephalography montages provide non-independent measurements influenced by numerous biological factors. This must be accounted for when examining effects of treatments or conditions upon these measures. Current approaches are limited by inflexibility to diverse measurement distributions, lack of capacity to examine multifactorial effects and/or assumed measurement independence. We present `gamlssTFCE`, combining generalised additive models for location, scale and shape, threshold-free cluster enhancement (TFCE) and family-wise error-controlled p-values. We examine group, sex and age effects in simulated event-related potential measurements (peak latency and amplitude) across 128 electrodes, benchmarking `gamlssTFCE` against Gaussian-TFCE, cluster-mass permutation testing, the maximum-statistic test and Benjamini–Hochberg false discovery rate control. For moderate and strong effects, average power exceeded 85% with 50 subjects and 99% with 100 or more, with false positive rates below 0.3%. Across sample sizes, `gamlssTFCE` provided comparable or superior power and specificity to benchmarked methods, with the exception of maximum-statistic (which conveyed modestly reduced family wise error rate with inferior power). The method can be implemented in the R package, `gamlssTFCE`.

## 1 Introduction

Electroencephalography (EEG) has become one of the most widely used neuroimaging procedures in neuroscience and psychology research, in addition to clinical neurology, thanks to its millisecond temporal resolution, non-invasiveness, low participant burden and relative affordability (Lönnqvist et al., 2025; Niso et al., 2022). High-density montages with 64, 128 or 256 electrodes are now routine, providing much finer spatial sampling of the scalp electric field than earlier low-density configurations (Abiri et al., 2022; Bruder et al., 2023). Similarly, with the development of optically-pumped magnetometers, recording of magnetoencephalography (MEG) across high density montages is increasingly cost-effective and accessible. Such dense electrode/sensor coverage allows the cortical generators of electromagnetic signals to be mapped in more detail. However, it also makes statistical inference substantially harder, as any effect must be assessed simultaneously across many spatially related recording sites.

A defining feature of high-density EEG/MEG is that measurements at different sensors are not independent. A signal from a single cortical source spreads three-dimensionally towards the scalp (dispersed by resistive head tissues, in the case of EEG), so the same source activity contributes to signals recorded by many sensors simultaneously. In particular, neighbouring sensors within spatially dense scalp montages are expected to capture signals of largely overlapping composition. In addition, co-activated cortical regions produce correlated responses throughout the scalp (Groppe et al., 2011a; Haufe et al., 2011). The ensemble of test statistics per sensor is therefore a spatially correlated field rather than a set of independent tests (Groppe et al., 2011a,b).

Currently, in the literature, various researchers apply per-electrode test statistics using a frequentist approach and then apply a correction to account for spatial correlation. Several families of methods aim to address this problem, and each controls a different version of the multiplicity error. False discovery rate (FDR) control (Benjamini and Hochberg, 1995) bounds the expected proportion of false discoveries rather than the probability of any false positive; it is simple and comparatively powerful, but it treats sensors as independent and can flag spatially scattered sensors that do not correspond to contiguous neural sources (Groppe et al., 2011a). Permutation-based family-wise error control using the maximum statistic provides valid, assumption-light inference and accounts for dependence through the permutation distribution of the largest statistic, but tends to be conservative because it does not reward spatial extent (Groppe et al., 2011b; Nichols and Holmes, 2002; Rosenthal et al., 2019; Winkler et al., 2014). Cluster-based permutation testing (Maris and Oostenveld, 2007) recovers sensitivity by pooling contiguous supra-threshold sensors into a cluster-level statistic. This approach is now standard practice in the field, and has been widely used for permutation inference on factorial and group-average neuroimaging designs (Mériaux et al., 2006; Nichols and Holmes, 2002; Suckling and Bullmore, 2004). Its conclusions, however, apply to a cluster as a whole rather than to any single sensor, and the resulting clusters depend on an arbitrary cluster-forming threshold, so the extent or location of electrodes affected within a surviving cluster cannot be determined (Rousselet, 2025; Sassenhagen and Draschkow, 2019).

Threshold-free cluster enhancement (TFCE) (Smith and Nichols, 2009) was introduced to remove that threshold choice via integrating evidence over all possible thresholds, so each sensor receives a score that combines its own statistic value with the spatial range of the cluster it belongs to; corrected p-values are then obtained by permutation (Mensen and Khatami, 2013; Preti et al., 2024). TFCE has been adapted for sensor-space event-related potential (ERP) inference and has efficient, well-documented implementations (Frossard and Renaud, 2021; Pernet et al., 2015; Spisák et al., 2019; Tregidgo et al., 2026). Recent methodological work continues to sharpen the choice among these methods, showing that maximum-statistic tests remain conservative, whereas cluster-based tests are sensitive but boundary-dependent (Geerligs and Maris, 2021; Tebbe et al., 2026; Visalli et al., 2024).

One limitation is shared by every current TFCE implementation. The input to the enhancement is a parametric test statistic, typically a t- or z-statistic from a Gaussian linear model, computed prior to TFCE (Smith and Nichols, 2009; Tregidgo et al., 2026). Multifactorial modelling is critical in many studies incorporating EEG/MEG measures, where variables such as age and sex can substantially affect neurophysiological activity of interest, and may interact with effects of a condition, disease or treatment of interest. However, such models, and therefore standard TFCE, test only for a difference in the mean under a Gaussian assumption and are blind to effects that act on the variance, skewness or tail behaviour of a response. Whether this matters in practice depends on the response variable. EEG/MEG and behavioural measures differ widely in their measurement scale: maximum, minimum and mean amplitudes are signed and real-valued, response latencies are strictly positive and typically right-skewed, and error rates are bounded proportions (Matzke and Wagenmakers, 2009; McMackin et al., 2020a; Whelan, 2010). Even for amplitude measures, where the central limit theorem motivates the approximate normality of subject-level averages, the approximation can weaken when trial counts are low after artefact rejection, or when the variance differs between groups (Larson and Clayson, 2024; Trenado et al., 2019). In addition, a group difference may appear only in the higher moments of a response, and any mean-only test is blind to such an effect (Hothorn et al., 2018; Voudouris et al., 2020).

A natural way to relax the Gaussian assumption and incorporate the option to model other parameters of a target distribution is the generalised additive model for location, scale and shape, GAMLSS (Rigby and Stasinopoulos, 2005; Stasinopoulos and Rigby, 2007). GAMLSS fits a chosen parametric distribution to a response, allows every distributional parameter, that is the location, scale, skewness and kurtosis, to depend on covariates through its own additive predictor, and selects the best-fitting family using information criteria (Rigby et al., 2019; Sidi et al., 2025; Stasinopoulos et al., 2017).

Neuroimaging has begun to adopt distributional and quantile regression, though mostly for normative and predictive modelling rather than for spatial inference (Meziani et al., 2019; Sidi et al., 2025). As such, the need for a method to perform tailored, flexible multvariate regression, and to account for spatial interdependence across high-density montages, have yet to be simultaneously addressed. For our purpose, the useful property is that GAMLSS yields a likelihood-ratio test (LRT) statistic for the effect of interest that is continuous, non-negative and computable independently at each sensor. This is precisely the kind of scalar field that TFCE was meant to enhance, and it is also the object of permutation mixed-effect analyses in the fMRI setting (Mériaux et al., 2006).

These observations motivate the development of `gamlssTFCE`, which combines adaptations of these two frameworks. The aim of this paper is to define and validate `gamlssTFCE`, a new framework that performs per-sensor distributional model selection, nested likelihood-ratio testing, TFCE spatial enhancement, and permutation-based family-wise error regulation across all N sensors of a high-density montage.

## 2 Materials and Methods

### 2.1 GAMLSS formulation and candidate distributions

Consider data from *n* subjects, indexed by *i* = 1, . .., *n*, recorded at *N* = 128 scalp electrodes, indexed by *e* = 1, . .., *N*. Each subject *i* is described by a design vector ***x***_*i*_. In the examples in this manuscript ***x***_*i*_ = (*g*_*i*_, *s*_*i*_, *a*_*i*_) ^⊤^, where g_*i*_ is a binary *group* indicator, *s*_*i*_ a binary *sex* indicator, and *a*_*i*_ a continuous *age* covariate, but additional covariates could be included in ***x***_*i*_ if desired. For a fixed electrode e and response variable, the per-subject value *Y*_*i,e*_ is modelled with a GAMLSS (Rigby and Stasinopoulos, 2005; Stasinopoulos et al., 2017):

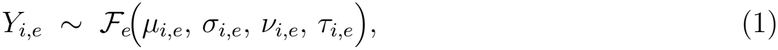

where *ℱ*_*e*_ is the parametric distribution assumed at electrode *e*, with location *µ*_*i,e*_, scale *σ*_*i,e*_, and shape parameters *ν*_*i,e*_ and *τ*_*i,e*_ (e.g., skewness and kurtosis, where applicable), and their associated link functions *η* (*·*) that can vary for each parameter, such as the location 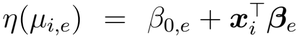, where *β*_0,*e*_ is the intercept and *β*_*e*_ = (*β*_1,*e*_, *β*_2,*e*_, *β*_3,*e*_) ^*⊤*^ contains the group, sex and age parameters at electrode *e*. The nature of distributional regression in the GAMLSS framework allows us to model every parameter of a selected distribution (Stasinopoulos et al., 2017). As this paper is the first introduction of GAMLSS in the TFCE context, we will focus on the location parameter *µ*_*i,e*_ and hold the remaining parameters constant across subjects, i.e., *σ*_*i,e*_ = *σ*_*e*_, *ν*_*i,e*_ = *ν*_*e*_ and *τ*_*i,e*_ = *τ*_*e*_, to illustrate the flexibility of the method.

As the proposed framework allows us to select different distributions that are more appropriate for the support of a response variable, we used two sets of distributions, inspired by two classical types of ERP component metrics: (i) peak amplitude with values *∈ ℝ* And (ii) peak latency with values *∈ ℝ* ^+^:

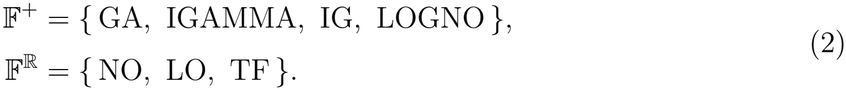

Here GA, IGAMMA, IG and LOGNO denote respectively the Gamma, inverse gamma, inverse Gaussian and log-normal distributions, and NO, LO and TF denote respectively the normal, logistic and Student-*t* families. The set of strictly positive distributions, F^+^, is associated with peak-latency responses and F^*ℝ*^ is associated with peak-amplitude responses. Note that other distributional families can be selected depending on the nature of the response variable. Hereafter, F denotes the candidate set of the response variable under analysis (F^+^ or F^ℝ^), and *ℱ* *∈* F a single candidate distributional family.

### 2.2 Distribution selection

For each electrode *e* and each candidate family *ℱ* *∈* F we fit the model of Eq. 1 with *ℱ*_*e*_ = *ℱ* and judged fit using three complementary criteria. The first is the generalised Akaike information criterion, GAIC_*ℱ,e*_ (Stasinopoulos et al., 2017). The second is a graphical goodness-of-fit summary, the *worm plot* (van Buuren and Fredriks, 2001), from which we take *ω*_*ℱ,e*_, the fraction of residual points falling outside its 95% confidence envelope (a well-calibrated model has *ω*_*ℱ,e*_ *≈* 0). Finally, the third metric, *ρ*_*ℱ,e*_, is the mean absolute deviation of the worm-plot points from zero, i.e., the average absolute difference between the ordered normalised quantile residuals and their expected standard normal quantiles (a well-calibrated model has *ρ*_*ℱ,e*_ *≈* 0). To combine these metrics on a common scale we min–max normalise, 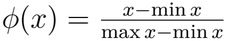, each metric and add them,

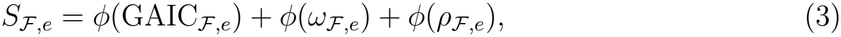

where *S*_*ℱ,e*_ ∈ [0, 3]. Therefore, this metric can be used for distribution selection by 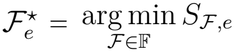 as the goodness-of-fit is improved with lower values of *S*_*ℱ,e*_. After applying this metric to every electrode, the result is a per-electrode map of selected distributions that is fixed for the rest of the pipeline.

### 2.3 Per-electrode hypothesis testing

Using the selected distribution at each electrode, we test the effect of interest through the nested likelihood-ratio statistic

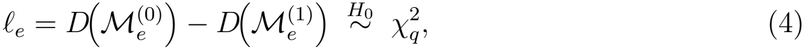

where 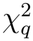 is the chi-squared distribution with *q* degrees of freedom, *q* being the difference in the number of parameters between 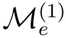 and 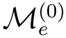, *D*(.) is the deviance function, 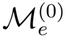 is the reduced model without the effect of interest, and 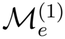 is the full model including the effect of interest. Each statistic is non-negative and serves as the TFCE input. We write the resulting per-electrode vector as ***ℓ*** = (*ℓ* _1_,. .., *ℓ* _*N*_ )^⊤^. Finally, after obtaining ***ℓ*** for the response of interest, the spatial relationships between electrodes are encoded as a graph *G* = (*V, ℰ* ), with node set *V* = *{*1,. .., *N }* and edge set *ℰ* . Each electrode was treated as a node in the graph, and an edge was placed between two electrodes when the distance between their scalp coordinates, ***c***_*e*_, was at most the neighbourhood radius *r*, in this manuscript we illustrated *r* = 40 mm, but other values can be used if needed. Thus, only electrodes that were sufficiently close on the scalp were considered neighbours (Mensen and Khatami, 2013). The same 128-electrode coordinate system, based on the electrode positioning utilised for BioSemi ActiveTwo/Active2.5 EEG systems (Biosemi B.V., Amsterdam, Netherlands), is used in every simulated replicate.

Given the LRT map ***ℓ***, we apply Threshold-Free Cluster Enhancement (TFCE) following Smith and Nichols (2009) and its EEG/MEG adaptations (Mensen and Khatami, 2013; Pernet et al., 2015) to enhance the likelihood-ratio test statistic. Let *G* denote the graph describing the neighbourhood structure among electrodes. For each electrode *e*, we evaluate TFCE over the discrete threshold sequence

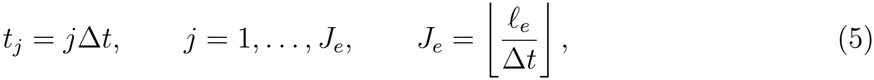

where *J*_*e*_ is the number of discrete thresholds that do not exceed the observed LRT statistic *ℓ*_*e*_ at electrode *e*. At each threshold *t*_*j*_, we identify the supra-threshold electrodes as

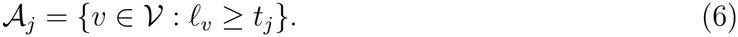

We then filter the graph *G* by retaining only the electrodes in *A*_*j*_ and the edges connecting them. Let *C*_*j*_(*e*) denote the connected cluster containing electrode *e* in this thresholded graph. Thus, *C*_*j*_(*e*) represents the threshold-specific cluster containing electrode *e*, and its membership and spatial extent may change as *t*_*j*_ increases. The enhanced LRT statistic at electrode *e* is calculated as

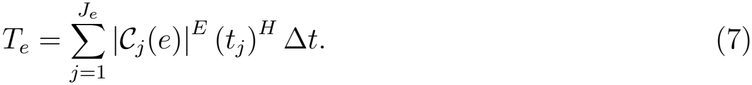

Here, |*C*_*j*_(*e*)| denotes the number of electrodes in the cluster containing electrode *e* after thresholding the LRT map at *t*_*j*_. Consequently, each electrode accumulates enhancement across all discrete thresholds from Δ*t* up to its own observed LRT value ℓ_*e*_. At each threshold, the contribution is determined jointly by the spatial extent of the electrode’s current cluster, |*C*_*j*_(*e*)|^*E*^, and by the LRT threshold height, (*t*_*j*_)^*H*^ . The exponent *E* controls the weight assigned to cluster extent, whereas *H* controls the weight assigned to statistic height. We used the standard values *E* = 0.5, *H* = 2, and Δ *t* = 0.1 (Biffi et al., 2018; Frossard and Renaud, 2021). This procedure yields the enhanced LRT map ***T*** = (*T*_1_,. .., *T*_*N*_ )^⊤^.

Following the original TFCE framework, we control the family-wise error rate (FWER) using a permutation-based maximum-statistic procedure (Winkler et al., 2014). The permutation method must generate LRT maps under the null hypothesis of no effect of interest, while preserving the spatial dependence between electrodes and the relationship between the response variable and the remaining covariates. By default, `gamlssTFCE` uses the Smith method, introduced for the general linear model (Winkler et al., 2014). Its counterpart for generalised linear models is the permutation of regressor residuals test (Potter, 2005; Werft and Benner, 2010), which permutes the least-squares residuals of the effect of interest on the remaining covariates and uses the LRT as test statistic. We adopt this approach for the location parameter of a GAMLSS, with a weighted residualisation, as an approximate permutation test.

Let ***Y***_*e*_ = (*Y*_1,*e*_,. .., *Y*_*n,e*_)^⊤^ and ***µ***_*e*_ = (*µ*_1,*e*_,. .., *µ*_*n,e*_)^⊤^ be the responses of the *n* subjects at electrode *e, e* = 1, . .., *N*, and their subject-specific locations, where each *µ*_*i,e*_ is determined by the covariates of subject *i* through Eq. 1, so that ***µ***_*e*_ is a function of the regression parameters at electrode *e*. The full model of Eq. 4 may be written as

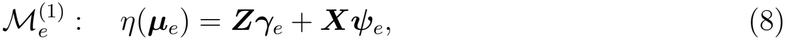

where *η* (*·*) is applied element-wise, ***X*** is the *n* ×*q* matrix whose columns encode the effect of interest, ***Z*** is the *n* × *m* matrix with the remaining columns of the design, including the intercept, row *i* of [***Z, X***] corresponds to subject *i*, and ***γ***_*e*_ ∈ ℝ ^*m*^ and *ψ*_*e*_ ∈ ℝ^*q*^ are parameter vectors. The reduced model 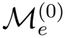 is Eq. 8 under the null hypothesis *H*_0,*e*_ : *ψ*_*e*_ = **0**, with *q* as in Eq. 4. For example, for the group effect, ***X*** = (*g*_1_,. .., *g*_*n*_)^⊤^ and row *i* of ***Z*** is (1, *s*_*i*_, *a*_*i*_), so that *ψ*_*e*_ = *β*_1,*e*_ and ***γ***_*e*_ = (*β*_0,*e*_, *β*_2,*e*_, *β*_3,*e*_)^⊤^ in the notation of Eq. 1. Thus, Eq. 8 is Eq. 1 for the *n* subjects with the columns of the design reordered: row *i* of [***Z, X***] contains the intercept and the elements of the design vector ***x***_*i*_, whereas ***X*** alone contains only the columns of the effect of interest. The Smith method permutes the part of ***X*** that is orthogonal to ***Z***,

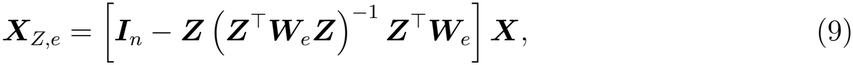

where ***I***_*n*_ is the *n* × *n* identity matrix, ***W***_*e*_ = diag(*w*_1,*e*_,. .., *w*_*n,e*_), and *w*_*i,e*_ *>* 0 is the iterative weight of *µ*_*i,e*_ at convergence of 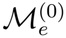, fitted under the selected distribution 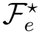 (Rigby and Stasinopoulos, 2005). These are the weights of the weighted linear model to which 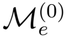 is equivalent at convergence. When *w*_*i,e*_ is constant in *i*, which is the case for all distributions in Eq. 2 except the inverse Gaussian, Eq. 9 is the least-squares residualisation of Potter (2005) and Werft and Benner (2010). Two properties hold exactly for any distribution and link function. First, ***Z***^⊤^ ***W***_*e*_***X***_*Z,e*_ = **0**, i.e., the observed ***X***_*Z,e*_ is orthogonal to the remaining covariates. Second, [***Z, X***_*Z,e*_] and [***Z, X***] have the same column space, so replacing ***X*** by ***X***_*Z,e*_ in Eq. 8 leaves 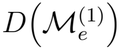, and therefore *ℓ*_*e*_ and *T*_*e*_, unchanged (Werft and Benner, 2010). For each permutation *b* = 1, . .., *B*, let *π*_*b*_ be a random permutation of the subject indices *{*1,. .., *n}*, i.e., a random reordering (*π*_*b*,1_,. .., *π*_*b,n*_) of these indices, where *π*_*b,i*_ is the index of the subject whose value is assigned to subject *i*, and ***P***_*b*_ the corresponding *n* × *n* permutation matrix, with one row and one column per subject, whose entry (*i, i*^*′*^) is 1 if *i*^*′*^ = *π*_*b,i*_ and 0 otherwise. Each row and each column of ***P***_*b*_ contains a single 1, so row *i* of ***P***_*b*_***X***_*Z,e*_ is row *π*_*b,i*_ of ***X***_*Z,e*_. For example, for *n* = 3 subjects, 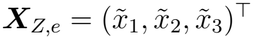 and *π*_*b*_ = (2, 3, 1), i.e., *π*_*b*,1_ = 2, *π*_*b*,2_ = 3 and *π*_*b*,3_ = 1,

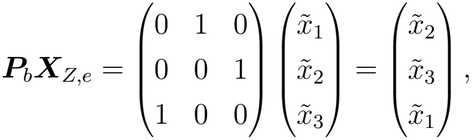

i.e., subject 1 receives the value of subject 2, subject 2 that of subject 3, and subject 3 that of subject 1, while the rows of ***Y***_*e*_ and ***Z*** remain in place. The identity permutation, *π*_*b,i*_ = *i*, gives ***P***_*b*_ = ***I***_*n*_ and recovers the observed statistic *ℓ*_*e*_. The permuted LRT statistic at electrode *e* is

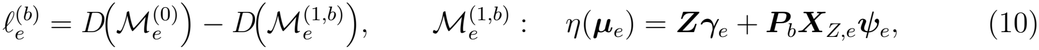

where 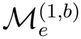 is fitted under 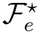. As ***Y***_*e*_ and ***Z*** are not permuted, 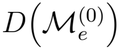 is computed once and each permutation requires a single GAMLSS fit per electrode. The same *π*_*b*_ is applied to all *N* electrodes, i.e., the permutation is carried out at the subject level, so each permuted map 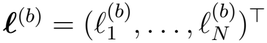 retains the spatial dependence between electrodes. Under *H*_0,*e*_, ***Y***_*e*_ does not depend on ***X*** given ***Z***, and 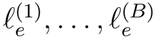 approximate the null distribution of *ℓ*_*e*_. As in the general linear model, this permutation test is not exact (Winkler et al., 2014), and two further aspects apply here: the variance of *Y*_*i,e*_ generally depends on *µ*_*i,e*_, so the subjects are not exchangeable (Halle and Langaas, 2016; Hemerik et al., 2020), and, when *w*_*i,e*_ varies between subjects, the orthogonality to ***Z*** holds for ***X***_*Z,e*_ but not for ***P***_*b*_***X***_*Z,e*_. Therefore, we assess the validity of the procedure empirically, through the FWER under the null configuration of the simulation study (Section 2.4). Finally, applying Eqs. 5–7 to *ℓ*^(*b* )^ yields the enhanced map 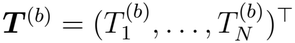, from which we retain the largest statistic,

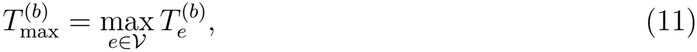

where 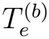 denotes the TFCE-enhanced LRT statistic at electrode *e* for permutation *b*. The collection 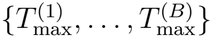 defines the empirical null distribution of the maximum TFCE statistic. The FWER-corrected *p*-value for the observed enhanced statistic *T*_*e*_ at electrode *e* is computed as

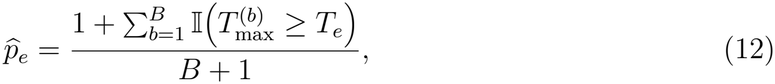

where I(*·*) is the indicator function. Thus, the corrected *p*-value is the proportion of permutation-wise maximum TFCE statistics that are at least as large as the observed score at electrode *e*. The addition of one to the numerator and denominator follows Phipson and Smyth (2010). Electrode *e* is declared significant at level *α* when 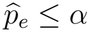. The full procedure, using the default Smith method, is summarised in Algorithm 1.

The gamlssTFCE package also implements two alternative permutation methods, which replace only Eq. 10. The Freedman–Lane method (Freedman and Lane, 1983) permutes the residuals of 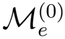. As these residuals are not exchangeable on the scale of the response variable outside the normal linear model (Halle and Langaas, 2016), we permute them on the quantile scale (Dunn and Smyth, 1996), as in the resampling of probability integral transform residuals of Warton et al. (2017). Let 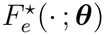 be the cumulative distribution function of 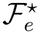 with parameter vector ***θ***, and 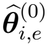 the parameters fitted for subject *i* under 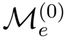. With 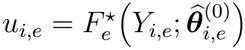, the permuted response is 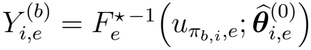, and 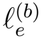 is obtained by refitting 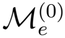 and 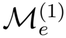 to 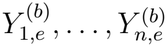, i.e., two GAMLSS fits per electrode per permutation. The label permutation method uses ***P***_*b*_***X*** in place of ***P***_*b*_***X***_*Z,e*_ in Eq. 10, which is appropriate when the effect of interest is independent of the remaining covariates, such as in randomised designs. Winkler et al. (2014) reported that the Freedman–Lane and Smith methods presented the best overall control of the error rate and power for the general linear model. We adopted the Smith method as the default because, like the Freedman–Lane method, it accounts for the remaining covariates while requiring less computation.

### 2.4 Simulation design

We validated the method with a two-part simulation study. The synthetic data were generated under the GAMLSS framework (Rigby and Stasinopoulos, 2005), so each electrode-level response was drawn from a target distribution *ℱ*(*µ*_*i,e*_, *σ*_*ℱ*_, *ν*_*ℱ*_ ) in which the location *µ*_*i,e*_ of subject *i* at electrode *e* carried the covariate effects through a linear predictor while the scale *σ*_*ℱ*_ and shape *ν*_*ℱ*_ were fixed at family-specific values chosen to make each distribution clearly recognisable; among the candidate distributions, only the Student-*t* has a shape parameter, its degrees of freedom *ν*_*ℱ*_ . We used three sample sizes, *n* ∈ *{*50, 100, 200*}*, where *n* is the number of subjects in the study. The location was linked to covariates through

#### Algorithm 1: GAMLSS–TFCE pipeline for one response variable

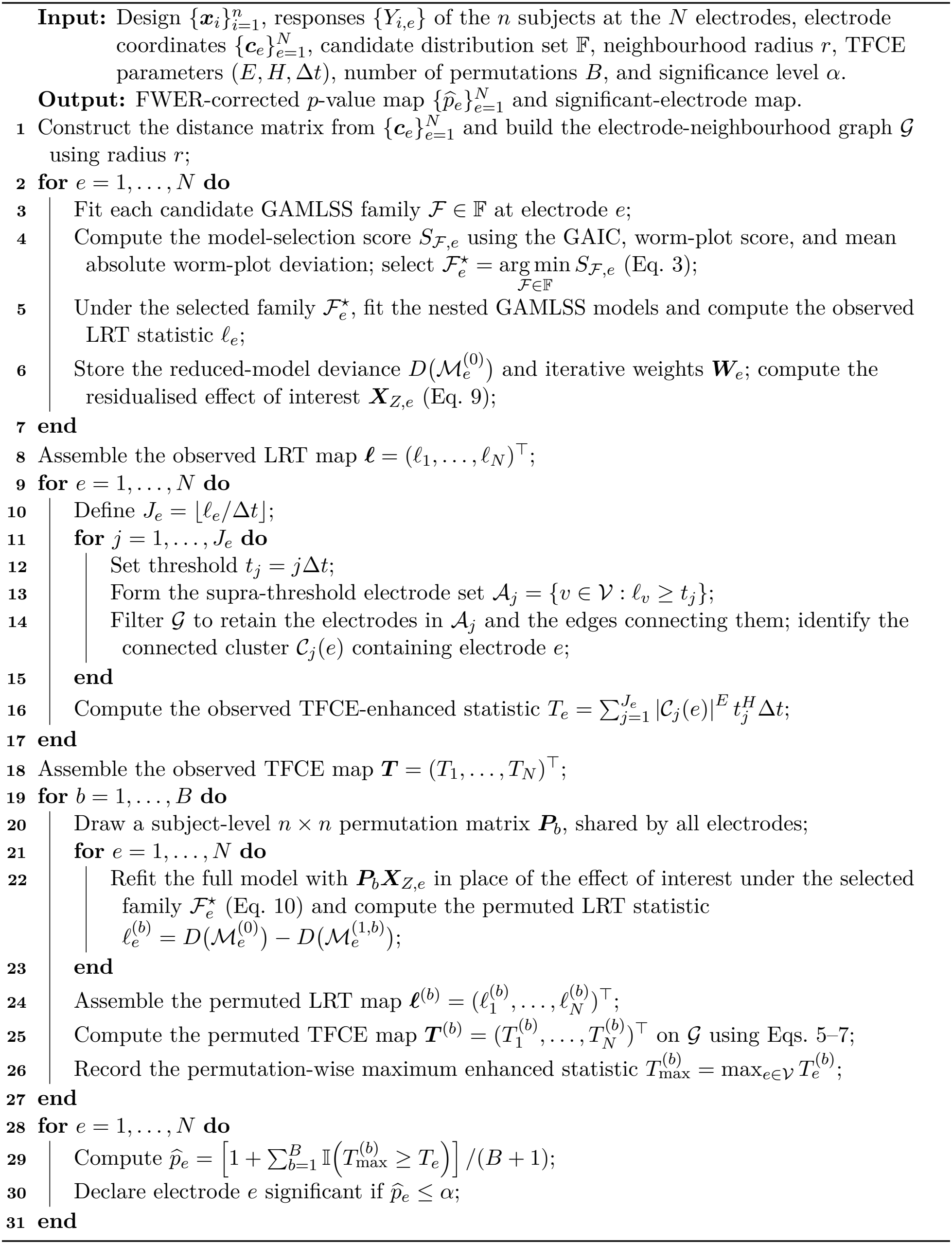

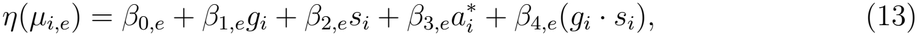

with standardised age 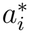, where *β*_0,*e*_, *β*_1,*e*_, *β*_2,*e*_, *β*_3,*e*_ and *β*_4,*e*_ are, respectively, the intercept, group, sex, age and group-by-sex interaction parameters at electrode *e*, as in Eq. 1 with the addition of the interaction. The distributions in F^R^ (NO, LO, TF) used the identity link, *η*(*µ*) = *µ*, and the strictly positive distributions in F^+^ (GA, IGAMMA, IG, LOGNO) used the log link, *η*(*µ*) = log *µ*. For the log-normal distribution, *µ*_*i,e*_ in Eq. 13 is the median of *Y*_*i,e*_; the models were fitted in the equivalent parameterisation in which the location is the mean of log *Y*_*i,e*_, with the identity link. In both parts of the study, the fitted model was the main-effects model of Eq. 1, with group, sex and standardised age, i.e., without the interaction term, including when the data were generated with *β*_4,*e*_ ≠ 0. The family-specific scale and shape of each distribution are presented in Table 1. The parameters were selected to produce separable regions of distributional shape space while maintaining numerical stability for GAMLSS fitting (Fernández and Steel, 1998; Stasinopoulos et al., 2017).

**Table 1:** Distributions used in the simulation study, their support, and fixed distributional parameters.

| **Distribution** | **Support** | ***σ*<sub>ℱ</sub>** | ***ν*<sub>ℱ</sub>** |
|---|---|---|---|
| Normal (NO) | ℝ | 1.0 | — |
| Logistic (LO) |  | 0.55 | — |
| Student-*t* (TF) |  | 1.0 | 3 |
| Gamma (GA) | ℝ<sup>+</sup> | 1.0 | — |
| Inverse gamma (IGAMMA) |  | 0.4 | — |
| Inverse Gaussian (IG) |  | 1.5 | — |
| Log-normal (LOGNO) |  | 1.3 | — |

The first part of the study concerns distribution recovery. Data were generated under a known family at every electrode and at the selection step the proposed index, *S*_*ℱ,e*_ (Eq. 3), was applied to select the appropriate distribution. A single distribution was used across all 128 electrodes under three covariate configurations, defined by the parameters of Eq. 13 with *β*_0,*e*_ = 0 and applied identically to every electrode: no effect (*null, β*_1,*e*_ = *β*_2,*e*_ = *β*_3,*e*_ = *β*_4,*e*_ = 0), main effects of group, sex and age (*main effects, β*_1,*e*_ = *β*_2,*e*_ = *β*_3,*e*_ = 0.3 and *β*_4,*e*_ = 0), and the same main effects with a group-by-sex interaction (*interaction, β*_1,*e*_ = *β*_2,*e*_ = *β*_3,*e*_ = *β*_4,*e*_ = 0.3). So, based on the classification obtained by *S*_*ℱ,e*_, we obtained the confusion matrix associated with the two types of support of classical response variables of ERP components: (i) peak amplitude (associated with F^ℝ^) and (ii) peak latency (associated with F^+^). Based on the confusion matrices, classical performance metrics were obtained, such as accuracy and F1-score.

The second part of the study concerns spatial effect detection. The responses were generated from the normal distribution for peak amplitude and from the Gamma distribution for peak latency, with a group effect only: some electrodes were selected to have a group effect of magnitude *δ*, i.e., in Eq. 13, *β*_1,*e*_ = *δ* at the selected electrodes and *β*_1,*e*_ = 0 at the remaining ones, with *β*_0,*e*_ = *β*_2,*e*_ = *β*_3,*e*_ = *β*_4,*e*_ = 0 at every electrode. We used *δ* ∈ {0, 0.6, 1.5, 2.4}, representing, respectively, the absence of an effect (*null*) and three levels of effect strength: *weak, moderate*, and *strong*. The selected electrodes with significant group effect have two spatial configurations, a *large cluster* or as several *small patches*. Figure 2 shows the two spatial configurations where a significant group effect was simulated within the 128-electrode montage: the large cluster contains 35 neighbouring electrodes, mimicking the spatially diffuse scalp topography of cortical evoked signals captured by EEG/MEG (Dukic et al., 2025), and the small patches consist of 10 isolated electrodes. Notably, while the former is typical for neural activity captured by scalp EEG/MEG, the latter was employed to also demonstrate applicability of the method for diverse measurement types. The same configurations are used for both response variables, every effect size and every sample size.

**Figure 1:**
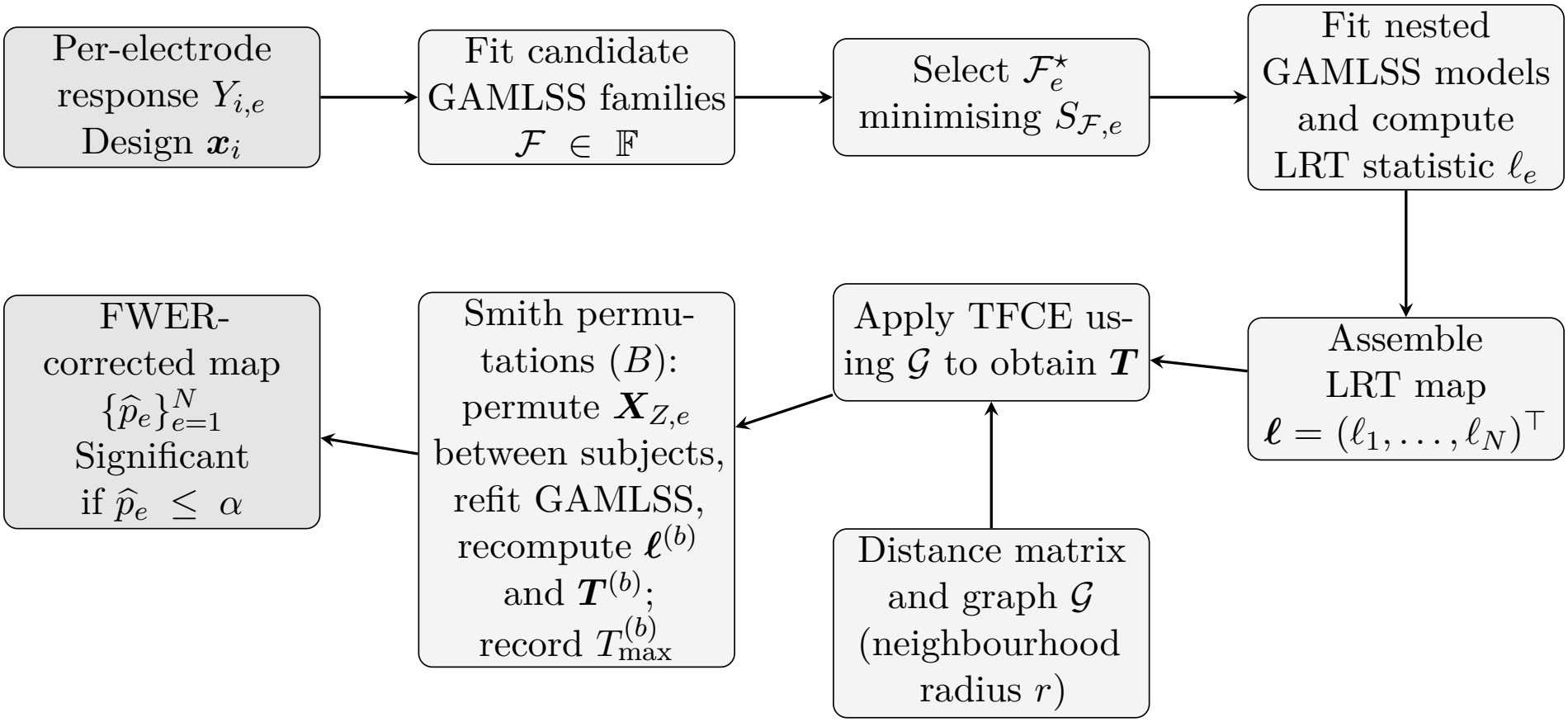
Diagram describing the complete `;gamlssTFCE`; pipeline for one response variable.

**Figure 2:**
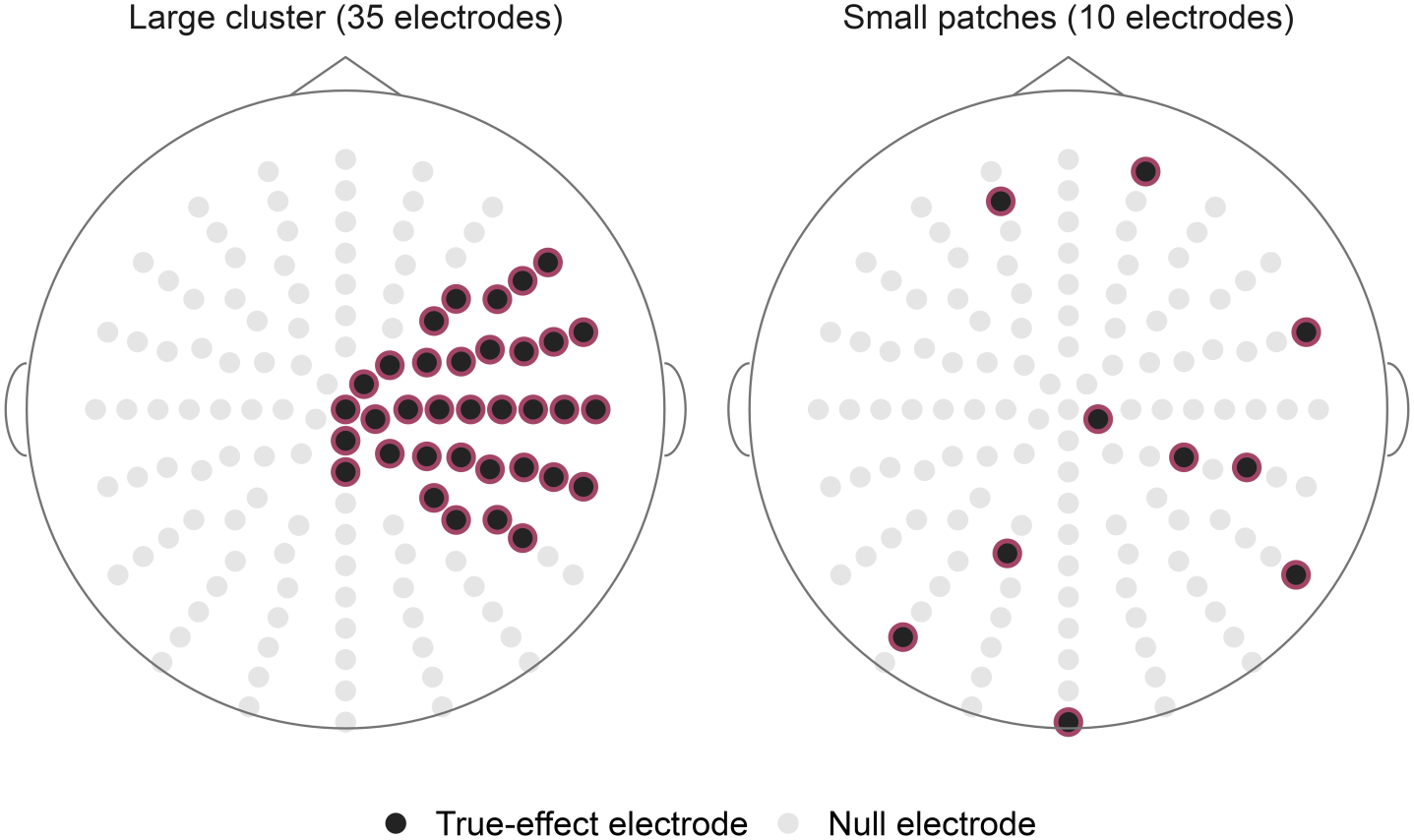
Spatial configurations of the electrodes with a true effect (dark, circled) used in the second part of the simulation study, shown on the 128-electrode montage viewed from above with the nose at the top: a large cluster of 35 neighbouring electrodes (left) and 10 isolated small patches (right). The remaining electrodes (grey) have no effect.

We then applied the `gamlssTFCE` framework to evaluate effect classification performance assuming *α* = 0.05, B = 4000, the default Smith permutation method in the `gamlssTFCE` package, *n* ∈ *{*50, 100, 200*}* subjects, and we repeated the simulation 100 times to extract performance metric variation across effect strength. As this problem is an imbalanced binary classification problem, with 35 or 10 true-effect electrodes out of 128, we calculated the true positives (TP), false positives (FP), true negatives (TN) and false negatives (FN). Thus, from them the power (TP rate over true-effect electrodes), specificity (TN rate over null electrodes), false discovery rate (FDR), family-wise error rate (FWER, the proportion of replicates with at least one false positive), and the Matthews correlation coefficient (MCC) (Chicco and Jurman, 2020), a balanced summary of detection quality were calculated. In addition, we report the detection frequency of each electrode, i.e., the proportion of replicates in which the electrode was declared significant, whose average over the true-effect electrodes is the power, and the false positive rate (FP rate over null electrodes, i.e., one minus the specificity).

Finally, we benchmarked the proposed approach against standard spatial inference procedures. To compare `gamlssTFCE` with the methods practitioners already use, we ran a benchmark focused on effect classification performance as previously described. Thus, peak amplitude and latency values were simulated from normal and gamma distributions using the same parameters described previously. On the identical simulated datasets, simulations, effect sizes and spatial patterns, we compared `gamlssTFCE` against four standard spatial inference methods for EEG and MEG: (i) Gaussian-TFCE, the same TFCE correction driven by an ordinary two-sample t-statistic rather than the likelihood-ratio statistics as input (Oostenveld et al., 2011; Smith and Nichols, 2009); (ii) cluster-based permutation testing on the cluster-mass statistic (Maris and Oostenveld, 2007); (iii) the maximum-statistic (*t*_max_) permutation test (Nichols and Holmes, 2002); and (iv) electrode-wise Benjamini–Hochberg false discovery rate (FDR-BH) control (Benjamini and Hochberg, 1995).

The `gamlssTFCE` approach was fully designed in the R programming language (R Core Team, 2026) and the benchmarked algorithms were implemented using MATLAB version R2025b (Mathworks Inc., MA, USA) as this is the most common programming language for the EEG/MEG context. The `gamlssTFCE` package is available at https://github.com/GabrielRPalma/gamlssTFCE, and the code related to the benchmark, and simulation studies using this package are available at https://github.com/GabrielRPalma/gamlssTFCE-Paper. Finally, we present a short tutorial of the proposed package in the Supplementary Material.

## 3 Results

### 3.1 Part I: recovery of the per-electrode distribution

Figure 3 displays classification accuracy for both responses across sample sizes and generating configurations. Overall, classification accuracy improved with sample size for both sets of distributions, F^+^ (peak latency) and F^ℝ^ (peak amplitude), with particularly high recovery for peak latency with 200 subjects. For the generating distributions in the set F^+^ (peak latency), the average accuracies for 50, 100 and 200 subjects were, respectively, 0.648 (sd = 0.171), 0.801 (sd = 0.133) and 0.904 (sd = 0.084) for the null configuration, 0.673 (sd = 0.162), 0.820 (sd = 0.134) and 0.914 (sd = 0.107) for the main-effect configuration, and 0.670 (sd = 0.165), 0.813 (sd = 0.147) and 0.904 (sd = 0.127) for the interaction configuration.

**Figure 3:**
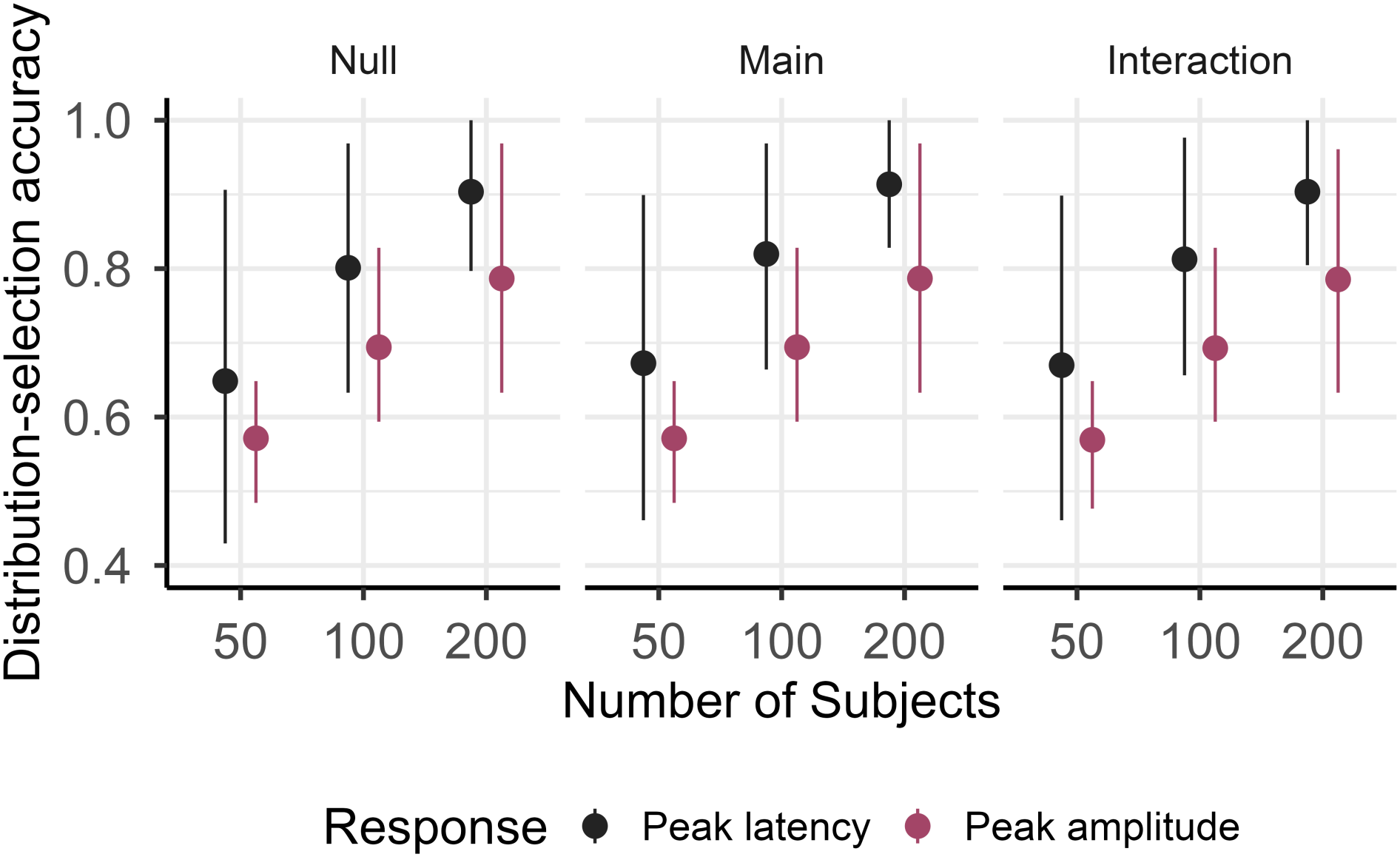
Average and intervals of 10% and 90% percentile distribution classification accuracy for peak latency (dark) and peak amplitude (purple) across number of subjects and type of effect.

For the generating distributions in the set F^ℝ^ (peak amplitude), average accuracies for 50, 100 and 200 subjects were, respectively, 0.571 (sd = 0.065), 0.694 (sd = 0.091) and 0.787 (sd = 0.131) for both the null and main-effect configurations, and 0.569 (sd = 0.066), 0.693 (sd = 0.091) and 0.786 (sd = 0.132) for the interaction configuration. Thus, the null and main-effect configurations yielded the same performance for peak amplitude at each sample size, whereas the interaction configuration differed only marginally. It indicates that the number of subjects, and not the type of effect, is the main factor driving the recovery of the generating distribution.

We sought to determine the specific distributions associated with misclassification for each distribution set. Figure 4 presents the confusion matrices generated by the proposed distribution-classification metric. Overall, the proportions of correct classifications increased with the number of subjects. Notably, for the distributions in the set F^+^, misclassifications occurred most frequently for the inverse gamma and inverse Gaussian distributions, reflecting their similarly right-skewed shapes. In contrast, the Gamma and log-normal distributions were rarely misclassified with 100 or more subjects. Considering the case with 100 subjects, the proposed algorithm misclassified the inverse Gaussian distribution as inverse gamma and log-normal in 12% and 20% of cases, respectively. Similarly, the inverse gamma distribution was misclassified as inverse Gaussian and log-normal in 10% and 18% of cases, respectively. The proportions of correct classifications for 50, 100 and 200 subjects were, respectively, 0.47, 0.67 and 0.85 for the inverse Gaussian, and 0.59, 0.70 and 0.80 for the inverse gamma distribution.

**Figure 4:**
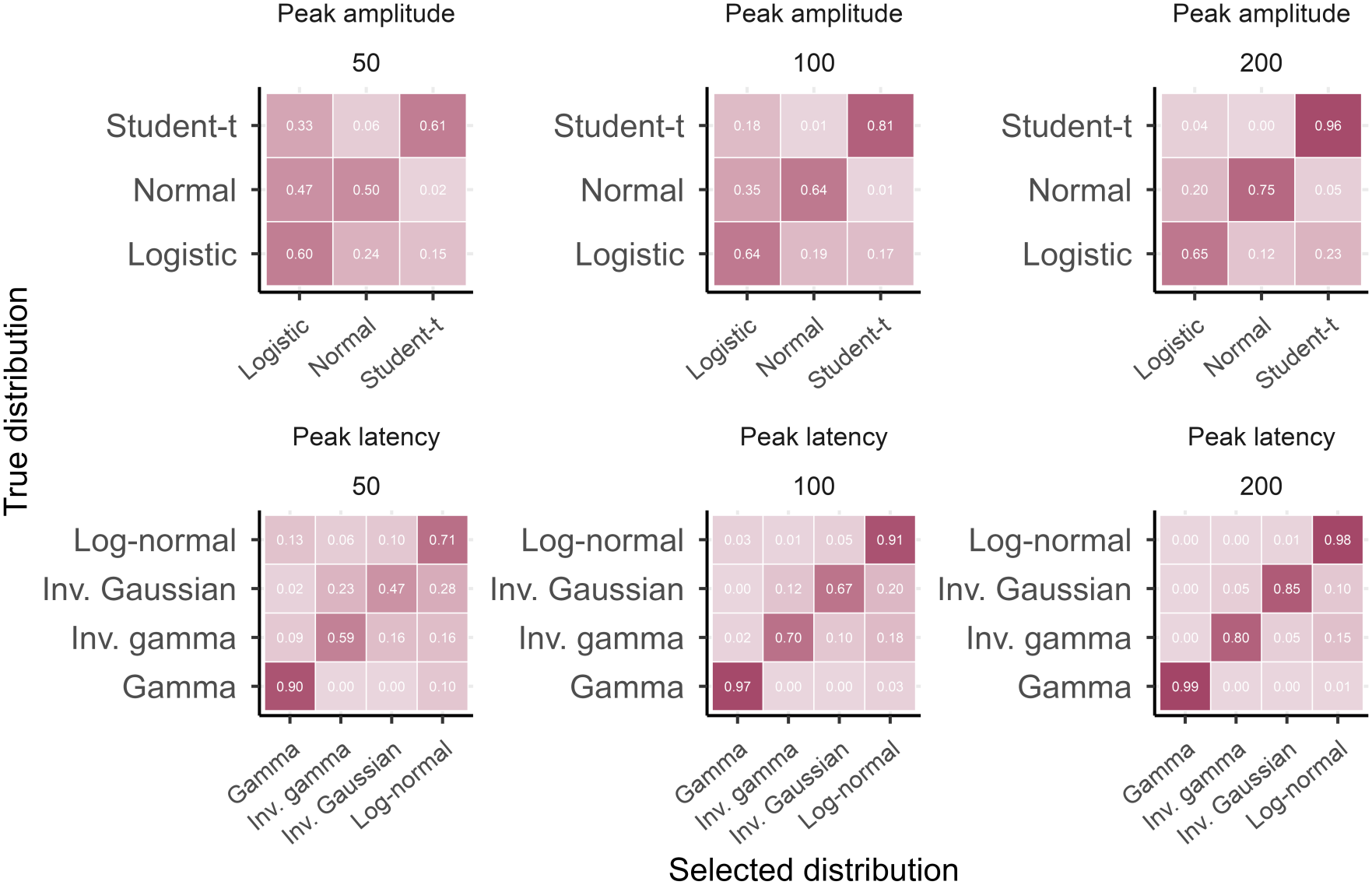
Distribution classification confusion matrices across response types (peak latency and peak amplitude) and number of subjects.

**Figure 5:**
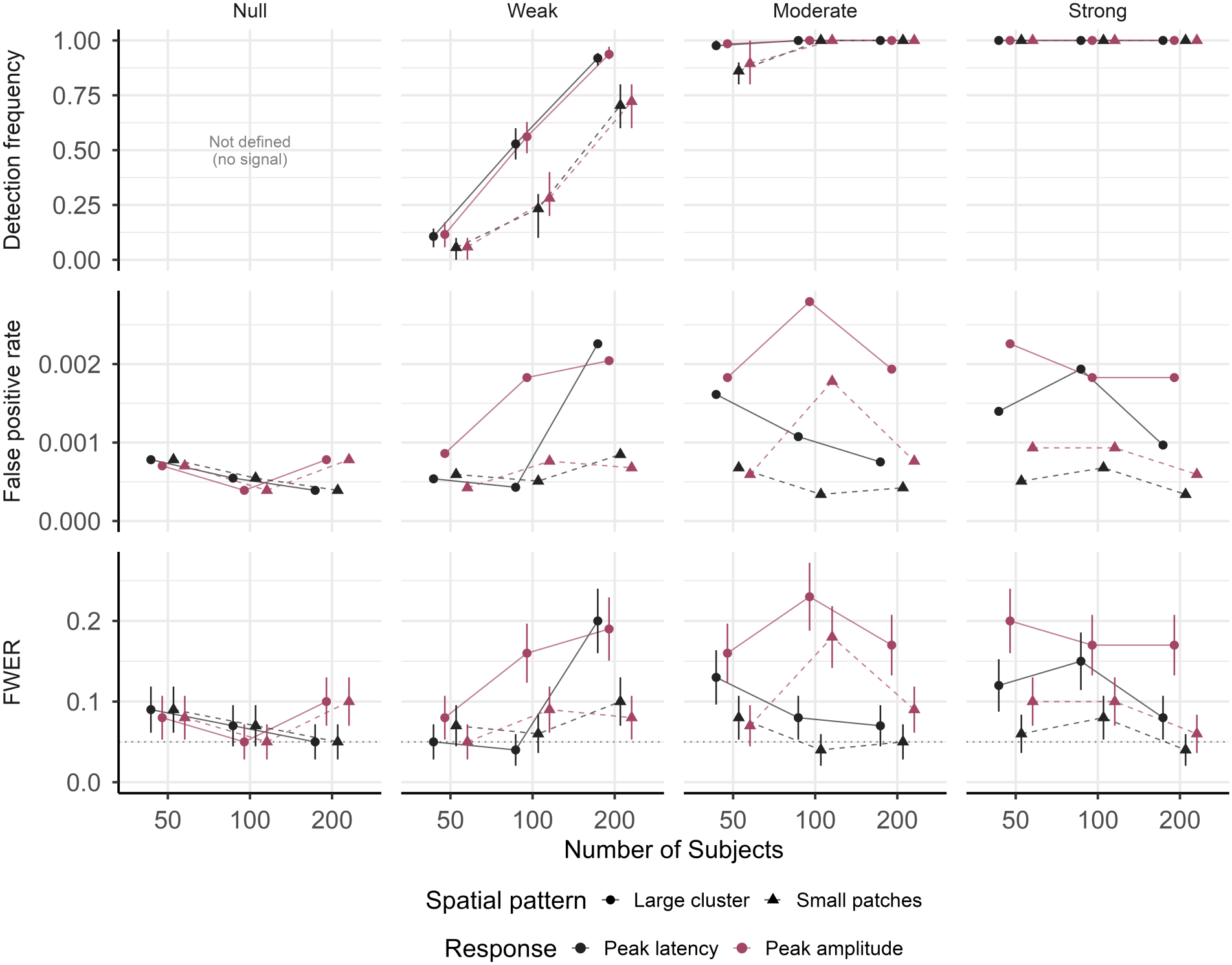
Average detection frequency (proportion of true-effect electrodes declared significant), false positive rate (proportion of null electrodes declared significant) and family-wise error rate (FWER, proportion of replicates with at least one false positive) over 100 replicates across number of subjects, effect sizes (columns), spatial configurations and response variables. Points are averages over the replicates. For the detection frequency and the false positive rate, vertical bars are the 25% and 75% percentiles of the replicate-level values, which are both zero for the false positive rate in every scenario; for the FWER, a single proportion of replicates, they are one standard error on each side of the estimate. The dotted line is the nominal level *α* = 0.05. The detection frequency is not defined for the null configuration.

For the distributions in the set F^ℝ^, misclassifications occurred most frequently between the normal and logistic distributions, again reflecting their similar shapes, whereas the Student’s t distribution showed fewer misclassifications as the number of subjects increased. Focusing on the case with 100 subjects, the proposed algorithm misclassified the normal distribution as logistic in 35% of cases. Likewise, the logistic distribution was misclassified as normal and Student’s t in 19% and 17% of cases, respectively. The proportions of correct classifications for 50, 100 and 200 subjects were, respectively, 0.61, 0.81 and 0.96 for the Student’s t, 0.50, 0.64 and 0.75 for the normal, and 0.60, 0.64 and 0.65 for the logistic distribution. It indicates that, for the logistic distribution, increasing the number of subjects brought only a marginal improvement.

### 3.2 Part II: spatial detection performance

Figure 6 displays spatial detection performance for both response types across effect sizes and spatial patterns. Overall, detection improved monotonically as the effect size increased for both peak amplitude and peak latency, with consistently better performance for spatially extended large-cluster effects than for focal small-patch effects, particularly under weak effects.

**Figure 6:**
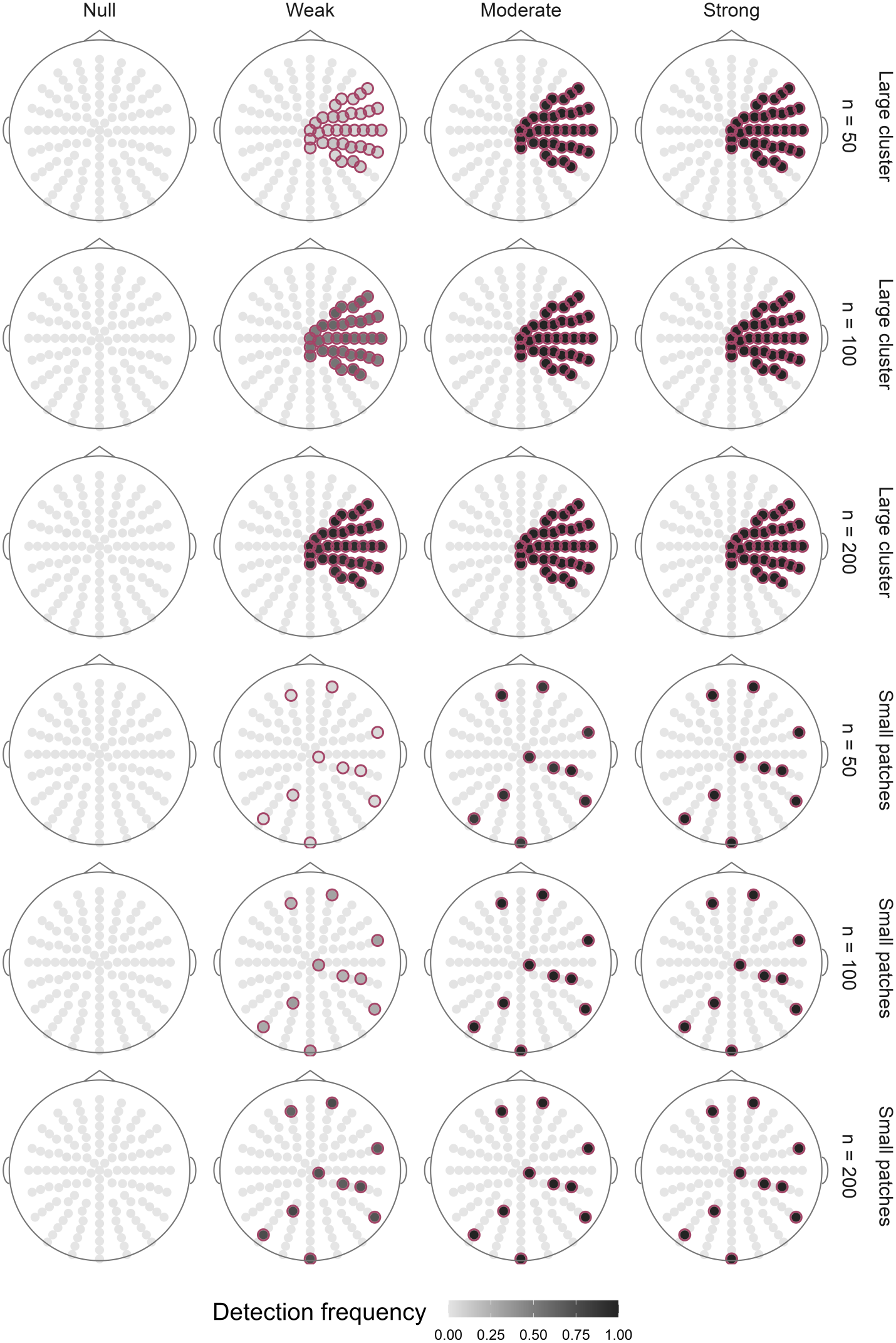
Detection frequency of each electrode (proportion of the 100 replicates in which the electrode was declared significant) for the peak-amplitude response. Columns step through the four effect sizes (null, weak, moderate, strong) and rows through the number of subjects (n = 50, 100, 200) for the large-cluster (top) and small-patch (bottom) spatial configurations. The true-effect electrodes are circled, and the montage is viewed from above with the nose at the top.

Figure 5 shows the detection frequency, false positive rate and FWER obtained over 100 replicates for 50, 100 and 200 subjects, and the complete spatial detection performance for every scenario is presented in Table S1 of the Supplementary Material. For weak effects, the detection frequency increased markedly with the number of subjects. Considering the large cluster, the average detection frequencies for 50, 100 and 200 subjects were, respectively, 0.12, 0.56 and 0.94 for peak amplitude, and 0.11, 0.53 and 0.92 for peak latency. Considering the small patches, they were, respectively, 0.06, 0.28 and 0.72 for peak amplitude, and 0.06, 0.23 and 0.70 for peak latency. For moderate effects with 50 subjects, the average detection frequencies for peak amplitude and peak latency were, respectively, 0.98 and 0.98 for the large cluster, and 0.90 and 0.86 for the small patches, and they were above 0.99 in every scenario with 100 and 200 subjects. For strong effects, the detection frequency was 1.00 for every response variable, spatial configuration and number of subjects. The MCC followed the same pattern (Table S1). For weak effects in the large cluster, the average MCC for 50, 100 and 200 subjects were, respectively, 0.27, 0.69 and 0.95 for peak amplitude, and 0.26, 0.67 and 0.94 for peak latency, and for moderate and strong effects it was above 0.91 in every scenario. It indicates that the number of subjects mainly affects the detection of weak effects, and that isolated electrodes require more subjects than a large cluster to reach the same detection frequency.

Figure 5 also shows that the average false positive rate remained below 0.003 in every scenario, which corresponds to an average specificity of at least 0.997 (Table S1). For the null configuration, the FWER for 50, 100 and 200 subjects were, respectively, 0.08, 0.05 and 0.10 for peak amplitude, and 0.09, 0.07 and 0.05 for peak latency, and the 95% Wilson confidence interval included the nominal level of 0.05 in five of these six cases, the exception being peak amplitude with 200 subjects (lower limit of 0.055). However, in the presence of an effect, the FWER was higher, mainly for the large cluster, where it reached 0.23 for peak amplitude (moderate effect, 100 subjects) and 0.20 for peak latency (weak effect, 200 subjects), whereas for the small patches it ranged from 0.04 to 0.18. Moreover, the FWER did not decrease with the number of subjects. For the large cluster, 80.5% of the false positives occurred at the 21 null electrodes neighbouring the cluster (within 40 mm of a true-effect electrode), which represent 22.6% of the null electrodes. It demonstrates that these false positives are mostly related to the spatial extension of a detected true effect cluster to its neighbouring electrodes. Figure 6 shows the detection frequency of each electrode for the peak-amplitude response.

For the null configuration, no electrode presented a visible detection frequency for any number of subjects. For weak effects, the detection frequency of the true-effect electrodes increased with the number of subjects, and with 200 subjects the large cluster was almost completely recovered. For moderate and strong effects, the true-effect electrodes of both spatial configurations were detected in nearly all replicates for every number of subjects.

### 3.3 gamlssTFCE benchmark with state-of-the-art methods

Figures 7 and 8 present the power and the FWER of `gamlssTFCE` and the four state-of-the-art methods for the large-cluster and small-patch spatial configurations, respectively, over the same 100 replicates of the Part II data for 50, 100 and 200 subjects and both response variables. The complete results, including the specificity and the MCC, are presented in Tables S2–S5 of the Supplementary Material. Overall, in the presence of an effect, `gamlssTFCE` presented a FWER closer to the nominal level than Gaussian-TFCE, cluster-permutation and FDR-BH for the large cluster, and a power at least as high as that of the maximum-statistic test, whereas for the small patches its performance was similar to that of Gaussian-TFCE and the maximum-statistic test.

**Figure 7:**
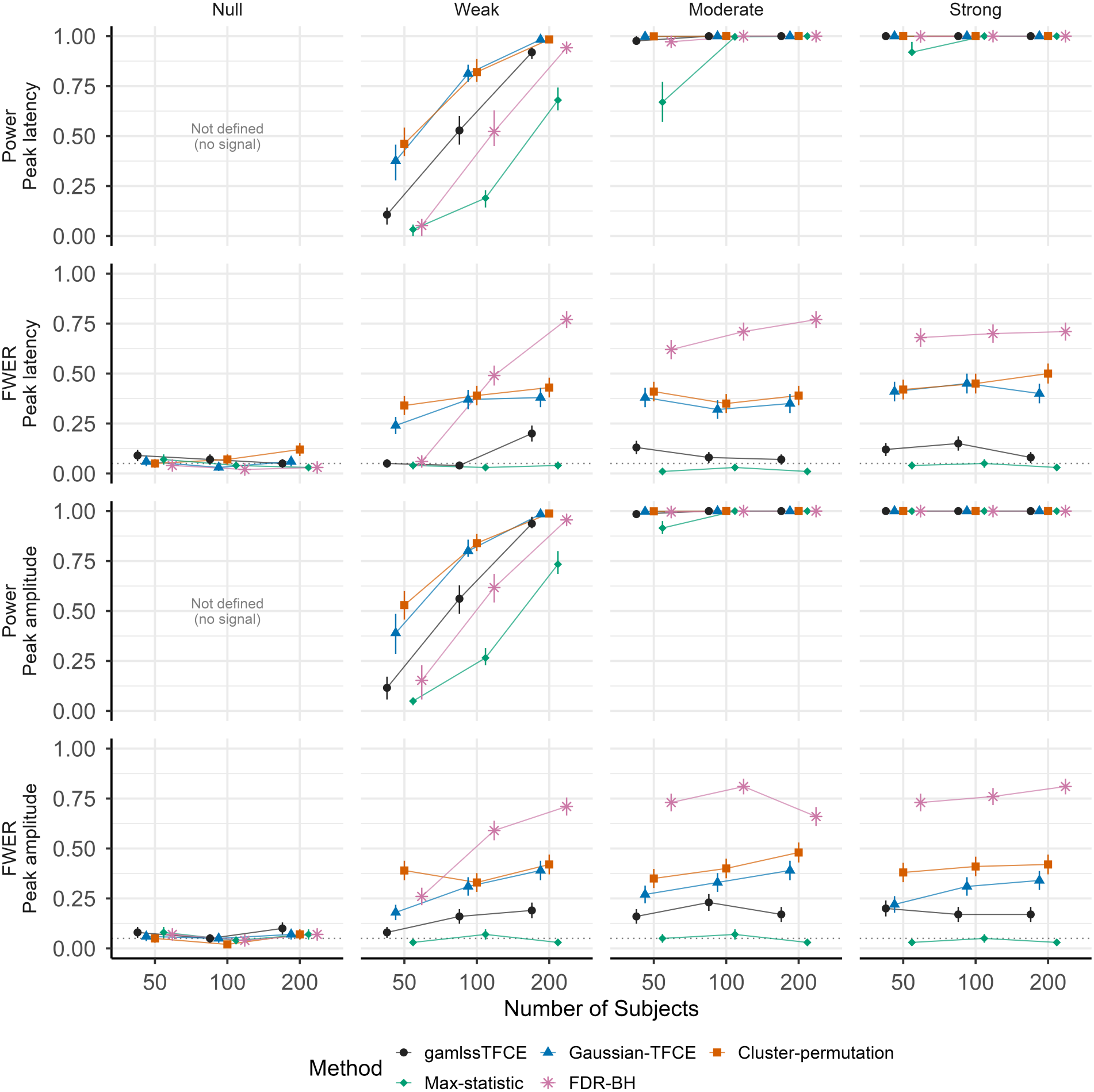
Power and family-wise error rate (FWER) of `gamlssTFCE` and the four benchmarked methods for the large-cluster spatial configuration, over 100 replicates across number of subjects, effect sizes (columns) and response variables. Points are averages over the replicates. For the power, vertical bars are the 25% and 75% percentiles of the replicate-level values; for the FWER, a single proportion of replicates, they are one standard error on each side of the estimate. The dotted line is the nominal level *α* = 0.05. The power is not defined for the null configuration.

**Figure 8:**
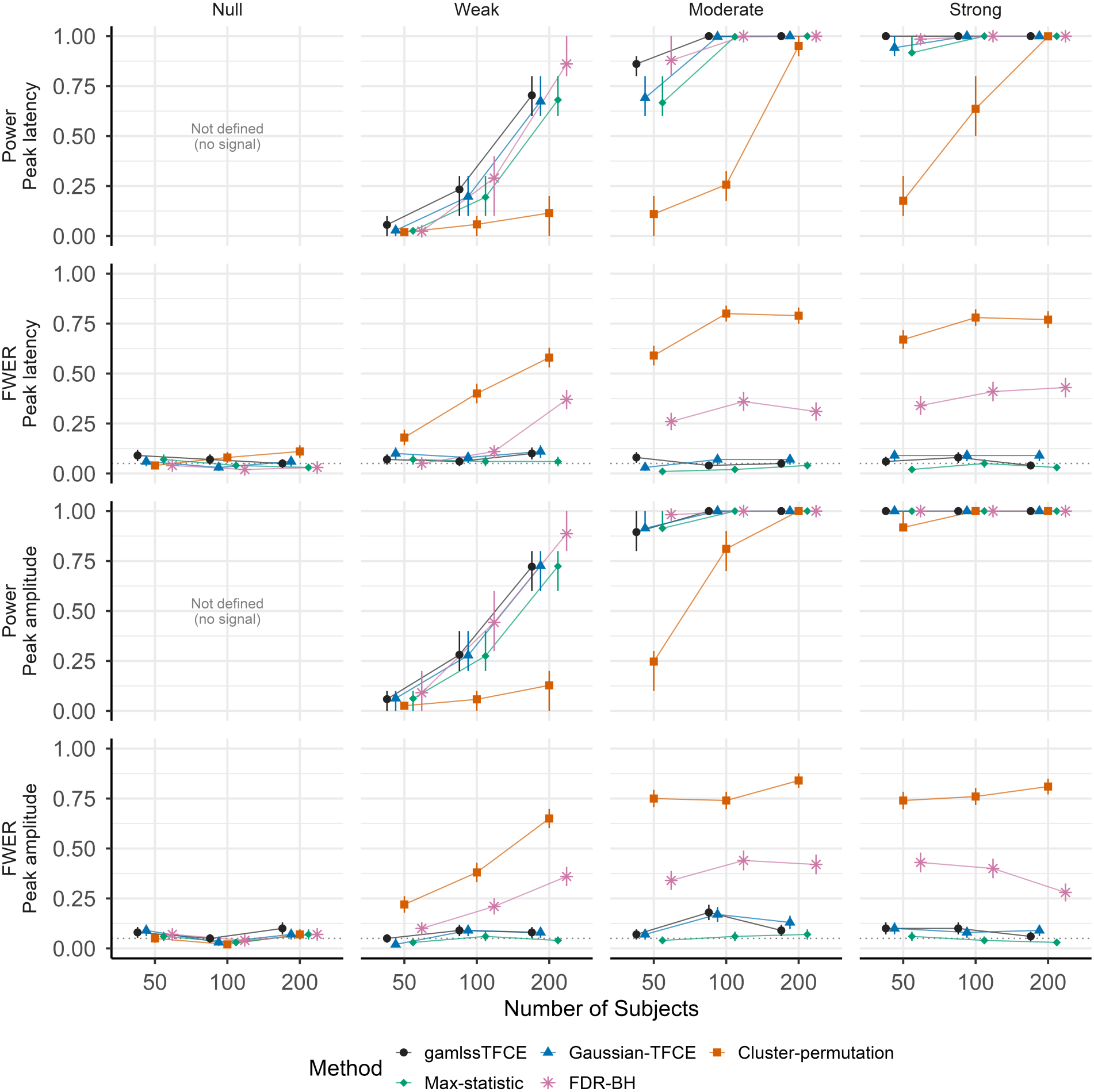
Power and family-wise error rate (FWER) of `gamlssTFCE` and the four benchmarked methods for the small-patch spatial configuration, over 100 replicates across number of subjects, effect sizes (columns) and response variables. Points are averages over the replicates. For the power, vertical bars are the 25% and 75% percentiles of the replicate-level values; for the FWER, a single proportion of replicates, they are one standard error on each side of the estimate. The dotted line is the nominal level *α* = 0.05. The power is not defined for the null configuration.

For the null configuration, all methods presented a FWER close to the nominal level for both response variables. Considering every number of subjects, the FWER ranged from 0.05 to 0.10 for `gamlssTFCE`, from 0.03 to 0.09 for Gaussian-TFCE, from 0.02 to 0.12 for cluster-permutation, from 0.03 to 0.08 for the maximum-statistic test, and from 0.02 to 0.07 for FDR-BH. The average specificity was at least 0.997 for every method. For weak effects in the large cluster (Figure 7), the performance differed markedly between methods. Considering peak latency, the average power for 50, 100 and 200 subjects was, respectively, 0.11, 0.53 and 0.92 for `gamlssTFCE`, 0.38, 0.81 and 0.98 for Gaussian-TFCE, 0.46, 0.82 and 0.98 for cluster-permutation, 0.03, 0.19 and 0.68 for the maximum-statistic test, and 0.05, 0.52 and 0.94 for FDR-BH. However, the higher power of Gaussian-TFCE and cluster-permutation was accompanied by a higher FWER, which was, respectively, 0.24, 0.37 and 0.38 for Gaussian-TFCE, and 0.34, 0.39 and 0.43 for cluster-permutation, whereas it was 0.05, 0.04 and 0.20 for `gamlssTFCE`, and at most 0.04 for the maximum-statistic test. For FDR-BH, which does not control the FWER, it increased from 0.06 with 50 subjects to 0.77 with 200 subjects. The results for peak amplitude followed the same pattern, with an average power for 50, 100 and 200 subjects of, respectively, 0.12, 0.56 and 0.94 for `gamlssTFCE`, and 0.39, 0.80 and 0.98 for Gaussian-TFCE.

For moderate and strong effects in the large cluster, the average power was at least 0.97 for every method, response variable and number of subjects, except for the maximum-statistic test with 50 subjects (0.67 and 0.92 for moderate and strong effects in peak latency, and 0.92 for moderate effects in peak amplitude). However, the methods differed in the FWER. For peak latency, it ranged from 0.07 to 0.15 for `gamlssTFCE`, from 0.32 to 0.45 for Gaussian-TFCE, from 0.35 to 0.50 for cluster-permutation, from 0.01 to 0.05 for the maximum-statistic test, and from 0.62 to 0.77 for FDR-BH. For peak amplitude, considering every effect size, it ranged from 0.08 to 0.23 for `gamlssTFCE`, from 0.18 to 0.39 for Gaussian-TFCE, from 0.33 to 0.48 for cluster-permutation, from 0.03 to 0.07 for the maximum-statistic test, and from 0.26 to 0.81 for FDR-BH.

For the small patches (Figure 8), `gamlssTFCE`, Gaussian-TFCE and the maximum-statistic test presented similar power and FWER for both response variables. In the presence of an effect, the FWER ranged from 0.04 to 0.18 for `gamlssTFCE`, from 0.02 to 0.17 for Gaussian-TFCE and from 0.01 to 0.07 for the maximum-statistic test. The exception was peak latency with 50 subjects, where the average power for moderate effects was 0.86 for `gamlssTFCE`, 0.69 for Gaussian-TFCE and 0.67 for the maximum-statistic test, and for strong effects it was, respectively, 1.00, 0.94 and 0.92. FDR-BH presented the highest power for weak effects (0.86 and 0.89 with 200 subjects for peak latency and peak amplitude, respectively, compared to 0.70 and 0.72 for `gamlssTFCE`), with a FWER between 0.05 and 0.44. In contrast, cluster-permutation presented the lowest power for the small patches (for moderate effects in peak latency, 0.11, 0.26 and 0.95 for 50, 100 and 200 subjects, respectively) and the highest FWER, which ranged from 0.18 to 0.84.

Therefore, the maximum-statistic test presented the lowest FWER in the presence of an effect, at the cost of a lower power for weak effects in a large cluster and for moderate effects with 50 subjects, whereas Gaussian-TFCE and cluster-permutation presented the highest power for weak effects in a large cluster, with a FWER between 0.18 and 0.50. The `gamlssTFCE` approach presented a FWER of at most 0.23 in every scenario, with a power for moderate and strong effects similar to that of the most powerful methods. It is important to note that cluster-permutation provides inference for a cluster as a whole and not for individual electrodes (Sassenhagen and Draschkow, 2019), which is consistent with its higher FWER at the electrode level and its low power for isolated electrodes, and that FDR-BH controls the false discovery rate, so its FWER is expected to increase with the number of true discoveries.

## 4 Discussion

In this paper, we proposed `gamlssTFCE`, a novel approach combining distributional regression and TFCE to allow covariate-adjusted inference on biosignals recorded across spatially dependent sensors, with a response distribution selected at each sensor. Our simulation study showed that the proposed selection metric recovered the generating distribution with a mean accuracy of approximately 0.91 for strictly positive responses and 0.79 for real-valued responses with 200 subjects, that moderate and strong group effects were detected with a mean power above 0.85 from 50 subjects, and that, for spatially extended effects, the electrode-level FWER was lower than that of Gaussian-TFCE and cluster-mass permutation testing in every scenario. This framework can support any distribution available in GAMLSS, multiple covariates, and effects on parameters other than the location, with applications across diverse electrophysiological, neuroimaging and other other high-dimensional datasets beyond the example provided here.

### 4.1 Examining Multivariate Effects upon EEG/MEG Across Spatially-Dependent Measures

The motivation for this work is a common requirement of clinical EEG/MEG studies, which is to compare a measure between groups at every sensor while accounting for factors such as age, sex and clinical characteristics, which influence these measures and are rarely balanced between groups (Bruder et al., 2023; Dukic et al., 2024; Tan et al., 2022). This is particularly relevant for neuroscientists examining EEG/MEG and other neuroimaging measurements, where an effect upon the measure must be attributable to a condition or treatment of interest (Dukic et al., 2025; McMackin et al., 2023). However, the spatial corrections most used in practice are applied to a *t*-statistic (Maris and Oostenveld, 2007; Mensen and Khatami, 2013), and the approaches based on the general linear model test only the mean of the response under a Gaussian assumption (Frossard and Renaud, 2021; Pernet et al., 2011; Winkler et al., 2014). Others have proposed combining TFCE with linear mixed-effects models (Visalli et al., 2024), which also assume Gaussian responses. Therefore, the proposed approach addresses an unmet need by combining a flexible model for multiple factors with a correction for spatially dependent comparisons. Further, by implementing the Smith method, generating the null distribution conditionally on the remaining covariates (Werft and Benner, 2010; Winkler et al., 2014), `gamlssTFCE` includes permutations that respect the relationship between effect of interest and covariates.

### 4.2 Improving Model Fit for Enhanced Prediction Accuracy

The TFCE has been applied almost exclusively to *t*- or *z*-statistics from Gaussian linear models (Mensen and Khatami, 2013; Smith and Nichols, 2009). We demonstrate a method by which the enhancement can instead be applied to the likelihood-ratio statistic of a distributional regression model, which is available for any response distribution and any set of covariates. Therefore, researchers analysing EEG/MEG data are no longer restricted to measures that are approximately normal, and can use the same spatial correction for strictly positive measures, such as latencies, while adjusting for covariates such as age and sex.

Previous work on generalised linear models has shown that selecting a distribution that respects the support of the response variable improves the goodness of fit, particularly for discrete data (Demétrio et al., 2014; Moral et al., 2017). Choosing between a discrete and a continuous distribution is, however, a simple case, given that the support alone identifies the candidates. In this study, we evaluated a more demanding case, which is the selection among continuous distributions that share the same support and differ only in shape, as occurs for peak amplitudes and latencies. The proposed metric identified the distributions of distinct shape, such as the Gamma, log-normal and Student-*t*, in most cases with 100 or more subjects, and the remaining misclassifications occurred between distributions of similar shape, for which the choice is expected to have a small effect on the test of the location parameter.

A cortical source is recorded by many neighbouring sensors, so a true effect in a dense montage is expected to span a cluster of electrodes, whereas an effect at isolated electrodes is less likely to be real (Dukic et al., 2025). The large-cluster scenario is therefore the most representative of EEG/MEG data, and it is where `gamlssTFCE` differed most from the benchmarked methods (Figure 7). In this scenario, the proposed approach produced fewer false positives than Gaussian-TFCE and cluster-permutation, with a mean FWER of 0.14 compared with 0.34 and 0.40, respectively, while maintaining a mean power of at least 0.97 for moderate and strong effects. The only cost was a lower power for weak effects (0.53 compared with 0.72 for Gaussian-TFCE). The maximum-statistic test presented the lowest FWER, but also the lowest power, and for the small patches (Figure 8) the three methods performed similarly. Moreover, moderate and strong effects, which are those pertinent to candidate biomarkers of disease or therapeutic effect, were detected with 50 subjects, and weak effects with 200 subjects. It indicates that the proposed approach performs well at sample sizes that are realistic for studies of healthy and clinical cohorts (Dukic et al., 2021; McMackin et al., 2020b). It is important to note that the Gaussian-TFCE and `gamlssTFCE` approaches differ in the per-electrode model, the test statistic and the permutation method, and that our simulation study does not separate the contribution of each of these components to the lower FWER.

### 4.3 Spatial accuracy of effect borders

In the presence of an effect, the three methods based on spatial support (`gamlssTFCE`, Gaussian-TFCE and cluster-permutation) presented a FWER above the nominal level of *α* = 0.05 in several scenarios, which indicates that this behaviour is not specific to our method. To examine this, we evaluated where false positives occurred. For the large cluster, the 21 null electrodes neighbouring the cluster represent 22.6% of the null electrodes. However, the share of the false positives that occurred at these electrodes for Gaussian-TFCE, cluster-permutation and `gamlssTFCE` were, respectively, 87.2%, 86.3% and 80.5%, whereas for the maximum-statistic test and FDR-BH, which do not use spatial support, they were, respectively, 23.2% and 19.1%, i.e., in proportion to the number of null electrodes. The small patches presented the same pattern, with shares of 90.8%, 74.6% and 68.5% for cluster-permutation, Gaussian-TFCE and `gamlssTFCE`, respectively, compared to the 52.5% of the null electrodes that neighbour a true-effect electrode. Moreover, when only the null electrodes that do not neighbour the large cluster were considered, the mean FWER for `gamlssTFCE`, cluster-permutation and Gaussian-TFCE were, respectively, 0.03, 0.04 and 0.05, i.e., at or below the nominal level.

This indicates that the FWER above the nominal level is related to the extension of a detected cluster to its neighbouring electrodes, and not to the detection of effects at locations distant from a true effect. This finding is consistent with the spatial support that these methods give to electrodes adjacent to a strong cluster, and with the fact that the maximum-statistic permutation procedure is calibrated under the null hypothesis of no effect at any electrode (Sassenhagen and Draschkow, 2019; Smith and Nichols, 2009). Therefore, the borders of a detected cluster should be interpreted with caution, regardless of the method used. Also, this pattern was less pronounced for `gamlssTFCE`, which presented the lowest number of false positives at the borders of the large cluster among these methods (211, compared to 675 for Gaussian-TFCE and 872 for cluster-permutation).

For the large-cluster spatial configuration, the `gamlssTFCE` present competitive power performance compared to the other methods, and in terms of FWER, its metrics were the second lowest competing directly with the max-statistic method for a moderate effect with 50 subjects. Our findings also show that the proposed method in the presented case obtained higher power than the max-statistic method, demonstrating its feasibility and promising use. Similar behaviour is illustrated by the strong effect case for both response variables. Finally, for small-patches spatial configurations with 50 subjects and moderate effect, the `gamlssTFCE` presented the highest power alongside with the FDR-BH method with lower FWER compared to the same method. A similar pattern appeared for strong effects, indicating an improvement for small samples sizes with the present of significance.

This balance has been considered for other spatial inference methods. Simulation studies with event-related potentials showed that cluster-based permutation tests are the most powerful approach for broadly distributed effects, whereas the maximum-statistic test presents a higher power for focal effects and provides strong control of the FWER (Groppe et al., 2011a,b), and that cluster-mass and TFCE statistics control the FWER when no effect is present (Pernet et al., 2015). The high FWER of Gaussian-TFCE and cluster-permutation in the presence of an effect agrees with these studies, given that these methods control the FWER only in the weak sense, i.e., under the global null hypothesis, and do not support inference about individual electrodes or time points within a detected cluster (Frossard and Renaud, 2022; Maris and Oostenveld, 2007; Sassenhagen and Draschkow, 2019). This limitation is known as the low spatial specificity of cluster-level inference (Rosenblatt et al., 2018; Woo et al., 2014), and it also affects the estimation of the onset of an effect in time (Rousselet, 2025). In addition, Noble et al. (2020) reported that TFCE approximately doubled the sensitivity of cluster-extent inference in functional magnetic resonance imaging data, while increasing the spatial bias of the detected effects, and Eklund et al. (2016) showed the importance of validating the FWER of spatial inference methods empirically. Our findings agree with this literature, as the gain in power of the cluster-based methods for weak effects was accompanied by false positives at the electrode level. Other researchers have proposed methods to obtain strong control of the FWER with a power close to that of cluster-based tests, such as the cluster depth tests (Frossard and Renaud, 2022), or to quantify the proportion of true effects within a detected cluster (Rosenblatt et al., 2018). However, these methods assume Gaussian linear models, and the `gamlssTFCE` approach shows the feasibility of reducing the electrode-level FWER of TFCE while modelling non-Gaussian response variables. This is relevant for neuroscientists interested in the localisation of an effect, such as the identification of the electrodes that differ between clinical groups, for which a false positive at a neighbouring electrode changes the interpretation of the result.

### 4.4 Study Limitations and future work

Finally, our work presents two limitations; the first one relates to the difficulties in obtaining a real EEG/MEG dataset that contains the ground truth for significant electrodes, which forces our work to be focused on simulated data as the data-generating mechanism is better controlled, as well as the factors included in the analysis. Secondly, additional response types, particularly discrete response variables, could be explored. However, we selected these two types of variables to illustrate commonly collected EEG/MEG responses. In future work, we will explore other response types and further examine the proposed method. Additional families of distributions and parameters will also be continually implemented in the R package to facilitate researchers’ exploration of new EEG/MEG non-Gaussian response variables. Extensions to the framework will be implemented, focusing on alternatives to TFCE, such as maximum statistics combined with the proposed framework. Finally, the inclusion of additional parameters, such as variance and kurtosis, will be incorporated into the framework.

## 5 Conclusion

`gamlssTFCE` combines per-electrode distributional model selection with TFCE-based spatial correction, enabling distribution-aware, family-wise error-controlled inference across an *N*-electrode montage. It provides a general framework that can accommodate various distribution families for modelling EEG/MEG-derived response variables. Our simulation study showed that the method identifies the correct response distribution at rates well above chance, particularly for distributions with clearly distinct shapes. In simulations, the method detected moderate-to-strong spatial group effects with high power while maintaining nearly 100% specificity., whereas weak focal effects remain challenging to detect, as expected. In a benchmark against four standard spatial inference methods, `gamlssTFCE` performed competitively with state-of-the-art approaches. These findings support the potential of this proposed method for analysing response variables that depart from normality, including discrete data, and for modelling distributional parameters beyond the mean.

## Data Availability

The gamlssTFCE package is available at https://github.com/GabrielRPalma/gamlssTFCE, and the code related to the benchmark, and simulation studies using this package are available at https://github.com/GabrielRPalma/gamlssTFCE-Paper. Finally, other methods used in the benchmark were implemented with FieldTrip (Oostenveld et al., 2011) and Mass Univariate ERP Toolbox (Groppe et al., 2011a) packages, which must be installed separately in MATLAB.

## Acknowledgements

This research was conducted with the financial support of The Galen and Hilary Weston Foundation.

## Conflict of interest

The authors declare no conflict of interest.

## Ethics statement

Not applicable.

## Notes

### Competing Interest Statement

The authors have declared no competing interest.

## References

Abiri, R., Borhani, S., Sellers, E. W., Jiang, Y., and Zhao, X. (2022). Past, present, and future of EEG-based BCI applications. Sensors, 22(9):3331.

Benjamini, Y. and Hochberg, Y. (1995). Controlling the false discovery rate: A practical and powerful approach to multiple testing. Journal of the Royal Statistical Society: Series B, 57(1):289–300.

Biffi, C. et al. (2018). Three-dimensional cardiovascular imaging-genetics: a mass-univariate framework. Bioinformatics, 34(1):97–103.

Bruder, J. M. et al. (2023). Stability, change, and reliable individual differences in electroencephalography measures: A lifespan perspective on progress and opportunities. Developmental Cognitive Neuroscience, 62:101265.

Chicco, D. and Jurman, G. (2020). The advantages of the matthews correlation coeffcient (mcc) over f1 score and accuracy in binary classification evaluation. BMC genomics, 21(1):6.

Delorme, A. and Makeig, S. (2004). Eeglab: an open source toolbox for analysis of single-trial eeg dynamics including independent component analysis. Journal of neuroscience methods, 134(1):9–21.

Demétrio, C. G. B., Hinde, J., and Moral, R. A. (2014). Models for Overdispersed Data in Entomology, pages 219–259. Springer International Publishing, Cham.

Dukic, S., Dukic, S., McMackin, R., McMackin, R., Costello, E., Costello, E., Metzger, M., Metzger, M., Buxó, T., Buxo, T., Fasano, A., Fasano, A., Chipika, R. H., Chipika, R. H., Pinto-Grau, M., Pinto-Grau, M., Schuster, C., Schuster, C., Hammond, M., Hammond, M., Heverin, M., Heverin, M., Coffey, A., Coffey, A., Broderick, M., Broderick, M., Iyer, P., Iyer, P. M., Mohr, K., Mohr, K., Gavin, B., Gavin, B., McLaughlin, R. L., McLaughlin, R. L., Pender, N., Pender, N., Bede, P., Bede, P., Muthuraman, M., Muthuraman, M., van den Berg, L., van den Berg, L. H., Hardiman, O., Hardiman, O., Nasseroleslami, B., and Nasseroleslami, B. (2021). Resting-state eeg reveals four subphenotypes of amyotrophic lateral sclerosis. Brain.

Dukic, S., Fasano, A., Coffey, A., Buxo, T., McMackin, R., Chipika, R., Heverin, M., Bede, P., Muthuraman, M., Lowery, M., Carson, R. G., Hardiman, O., and Nasseroleslami, B. (2024). Electroencephalographic -band oscillations in the sensorimotor network reflect motor symptom severity in amyotrophic lateral sclerosis. European Journal of Neurology.

Dukic, S., Govaarts, R., Hillebrand, A., de Visser, M., Seeck, M., and McMackin, R. (2025). Novel approaches to eeg and meg in motor neurone disease: Ifcn handbook chapter. Clinical Neurophysiology Practice, 10:301–315.

Dunn, P. K. and Smyth, G. K. (1996). Randomized quantile residuals. Journal of Computational and Graphical Statistics, 5(3):236–244.

Eklund, A., Nichols, T. E., and Knutsson, H. (2016). Cluster failure: Why fMRI inferences for spatial extent have inflated false-positive rates. Proceedings of the National Academy of Sciences, 113(28):7900–7905.

Fernández, C. and Steel, M. F. J. (1998). On bayesian modeling of fat tails and skewness.Journal of the American Statistical Association, 93(441):359–371.

Freedman, D. and Lane, D. (1983). A nonstochastic interpretation of reported significance levels. Journal of Business & Economic Statistics, 1(4):292–298.

Frossard, J. and Renaud, O. (2021). Permutation tests for regression, anova, and comparison of signals: the permuco package. Journal of Statistical Software, 99(15):1–32.

Frossard, J. and Renaud, O. (2022). The cluster depth tests: Toward point-wise strong control of the family-wise error rate in massively univariate tests with application to M/EEG. NeuroImage, 247:118824.

Geerligs, L. and Maris, E. (2021). Improving the sensitivity of cluster-based statistics for functional magnetic resonance imaging data. Human Brain Mapping, 42(9):2746–2765.

Groppe, D. M., Urbach, T. P., and Kutas, M. (2011a). Mass univariate analysis of event-related brain potentials/fields I: A critical tutorial review. Psychophysiology, 48(12):1711–1725.

Groppe, D. M., Urbach, T. P., and Kutas, M. (2011b). Mass univariate analysis of eventrelated brain potentials/fields II: Simulation studies. Psychophysiology, 48(12):1726–1737.

Halle, K. K. and Langaas, M. (2016). Permutation in genetic association studies with covariates: controlling the familywise error rate with score tests in generalized linear models. arXiv preprint 1612.07010.

Haufe, S. et al. (2011). Identifying brain effective connectivity patterns from EEG: performance of Granger causality, DTF, PDC and PSI on simulated data. BMC Neuroscience, 12(Suppl 1):P141.

Hemerik, J., Goeman, J. J., and Finos, L. (2020). Robust testing in generalized linear models by sign flipping score contributions. Journal of the Royal Statistical Society: Series B, 82(3):841–864.

Hothorn, T., Möst, L., and Bühlmann, P. (2018). Most likely transformations. Scandinavian Journal of Statistics, 45(1):110–134.

Larson, M. J. and Clayson, P. E. (2024). Intraindividual variability of event-related potentials in psychosis: A registered report. Psychophysiology.

Lönnqvist, I. et al. (2025). Electroencephalography (EEG) and the quest for an inclusive and global neuroscience. European Journal of Neuroscience.

Maris, E. and Oostenveld, R. (2007). Nonparametric statistical testing of EEG- and MEG-data. Journal of Neuroscience Methods, 164(1):177–190.

Matzke, D. and Wagenmakers, E.-J. (2009). Psychological interpretation of the ex-Gaussian and shifted Wald parameters: A diffusion model analysis. Psychonomic Bulletin & Review, 16(5):798–817.

McMackin, R., Bede, P., Ingre, C., Malaspina, A., and Hardiman, O. (2023). Biomarkers in amyotrophic lateral sclerosis: current status and future prospects. null.

McMackin, R., Iyer, P. M., Harbourne, M., Omen, O., Bede, P., Dukic, S., Nasseroleslami, B., Pender, N., Hardiman, O., and Lalor, E. C. (2020a). Localization of brain networks engaged by the sustained attention to response task provides quantitative markers of executive impairment in amyotrophic lateral sclerosis. Frontiers in Neuroscience, 14:524.

McMackin, R., McMackin, R., Dukic, S., Dukic, S., Costello, E., Costello, E., Pinto-Grau, M., Pinto-Grau, M., Fasano, A., Fasano, A., Buxó, T., Buxo, T., Heverin, M., Heverin, M., Reilly, R. B., Reilly, R. B., Muthuraman, M., Muthuraman, M., Pender, N., Pender, N., Hardiman, O., Hardiman, O., Nasseroleslami, B., and Nasseroleslami, B. (2020b). Localization of brain networks engaged by the sustained attention to response task provides quantitative markers of executive impairment in amyotrophic lateral sclerosis. Cerebral Cortex.

Mensen, A. and Khatami, R. (2013). Advanced EEG analysis using threshold-free cluster-enhancement and non-parametric statistics. NeuroImage, 67:111–118.

Mériaux, S., Roche, A., Dehaene-Lambertz, G., Thirion, B., and Poline, J.-B. (2006). Combined permutation test and mixed-effect model for group average analysis in fMRI. Human Brain Mapping, 27(5):402–410.

Meziani, A., Djouani, K., Medkour, T., and Chibani, A. (2019). A lasso quantile periodogram based feature extraction for eeg-based motor imagery. Journal of Neuroscience Methods, 328:108434.

Moral, R. A., Hinde, J., and Demétrio, C. G. B. (2017). Half-normal plots and overdispersed models in r: The hnp package. Journal of Statistical Software, 81(10):1–23.

Nichols, T. E. and Holmes, A. P. (2002). Nonparametric permutation tests for functional neuroimaging: A primer with examples. Human Brain Mapping, 15(1):1–25.

Niso, G., Romero, E., Moreau, J. T., Araujo, A., Krol, L. R., et al. (2022). Good scientific practice in EEG and MEG research: Progress and perspectives. NeuroImage, 257:119056.

Noble, S., Scheinost, D., and Constable, R. T. (2020). Cluster failure or power failure?Evaluating sensitivity in cluster-level inference. NeuroImage, 209:116468.

Oostenveld, R., Fries, P., Maris, E., and Schoffelen, J.-M. (2011). FieldTrip: Open source software for advanced analysis of MEG, EEG, and invasive electrophysiological data. Computational Intelligence and Neuroscience, 2011:156869.

Pernet, C. R., Chauveau, N., Gaspar, C., and Yvert, G. (2011). LIMO EEG: A toolbox for hierarchical LInear MOdeling of ElectroEncephaloGraphic data. Computational Intelligence and Neuroscience, 2011:831409.

Pernet, C. R., Latinus, M., Nichols, T. E., and Rousselet, G. A. (2015). Cluster-based computational methods for mass univariate analyses of event-related brain potentials/fields. Journal of Neuroscience Methods, 250:85–93.

Phipson, B. and Smyth, G. K. (2010). Permutation p-values should never be zero: calculating exact p-values when permutations are randomly drawn. Statistical Applications in Genetics and Molecular Biology, 9(1).

Potter, D. M. (2005). A permutation test for inference in logistic regression with small-and moderate-sized data sets. Statistics in Medicine, 24(5):693–708.

Preti, E. et al. (2024). Temporal electroencephalography traits dissociating tactile information and cross-modal congruence effects. Sensors, 24(1):45.

R Core Team (2026). R: A Language and Environment for Statistical Computing. R Foundation for Statistical Computing, Vienna, Austria.

Rigby, R. A. and Stasinopoulos, D. M. (2005). Generalized additive models for location, scale and shape. Journal of the Royal Statistical Society: Series C (Applied Statistics), 54(3):507–554.

Rigby, R. A., Stasinopoulos, D. M., Heller, G. Z., and De Bastiani, F. (2019). Distributions for Modelling Location, Scale, and Shape: Using GAMLSS in R. CRC Press, Boca Raton, FL.

Rosenblatt, J. D., Finos, L., Weeda, W. D., Solari, A., and Goeman, J. J. (2018). All-resolutions inference for brain imaging. NeuroImage, 181:786–796.

Rosenthal, C. R. et al. (2019). Having your cake and eating it too: Flexibility and power with mass univariate statistics for ERP data. Psychophysiology, 56(2):e13264.

Rousselet, G. A. (2025). Using cluster-based permutation tests to estimate MEG/EEG onsets: How bad is it? European Journal of Neuroscience.

Sassenhagen, J. and Draschkow, D. (2019). Cluster-based permutation tests of MEG/EEG data do not establish significance of effect latency or location. Psychophysiology, 56(6):e13335.

Sidi, M. E. M., Kuş, C., Kokmaz, M. Ç., Pekgör, A., and Karakaya, K. (2025). On a unit-eeg quantile regression analysis. In Statistical Outliers and Related Topics, pages 292–318. CRC Press.

Smith, S. M. and Nichols, T. E. (2009). Threshold-free cluster enhancement: Addressing problems of smoothing, threshold dependence and localisation in cluster inference. NeuroImage, 44(1):83–98.

Spisák, T., Spisák, Z., Zunhammer, M., Bingel, U., Smith, S., Nichols, T., and Kincses, T. (2019). Probabilistic TFCE: A generalized combination of cluster size and voxel intensity to increase statistical power. NeuroImage, 185:12–26.

Stasinopoulos, D. M. and Rigby, R. A. (2007). Generalized additive models for location scale and shape (GAMLSS) in R. Journal of Statistical Software, 23(7):1–46.

Stasinopoulos, D. M., Rigby, R. A., Heller, G. Z., Voudouris, V., and De Bastiani, F. (2017). Flexible Regression and Smoothing: Using GAMLSS in R. CRC Press, Boca Raton, FL.

Suckling, J. and Bullmore, E. (2004). Permutation tests for factorially designed neuroimaging experiments. Human Brain Mapping, 22(3):193–205.

Tan, H. H. G., Tan, H. H. G., Westeneng, H., Westeneng, H., Nitert, A. D., Nitert, A. D., van Veenhuijzen, K., van Veenhuijzen, K., Meier, J., Meier, J., van der Burgh, H. K., van der Burgh, H. K., van Zandvoort, M. J., van Zandvoort, M., van Es, M. A., van Es, M. A., Veldink, J. H., Veldink, J. H., van den Berg, L. H., and van den Berg, L. H. (2022). Mri clustering reveals three als subtypes with unique neurodegeneration patterns. Annals of Neurology.

Tebbe, A.-L., Panitz, C., and Keil, A. (2026). Comparing methods for mass-univariate analysis of human EEG. Journal of Neuroscience Methods.

Tregidgo, H. F. J., Markiewicz, P. J., Sheridan, G. J., et al. (2026). eTFCE: Exact threshold-free cluster enhancement. NeuroImage, 306:120986.

Trenado, C., González-Ramírez, A., et al. (2019). The potential of trial-by-trial variabilities of ongoing-EEG, evoked potentials, event related potentials and fMRI as diagnostic markers for neuropsychiatric disorders. Frontiers in Neuroscience, 12:850.

van Buuren, S. and Fredriks, M. (2001). Worm plot: a simple diagnostic device for modelling growth reference curves. Statistics in Medicine, 20(8):1259–1277.

Visalli, A., Montefinese, M., Viviani, G., Finos, L., Vallesi, A., and Ambrosini, E. (2024). lmeEEG: Mass linear mixed-effects modeling of EEG data with crossed random effects. Journal of Neuroscience Methods, 401:109991.

Voudouris, V., Stasinopoulos, D. M., and Rigby, R. A. (2020). Beyond mean effects: modelling location, scale, and shape parameters using GAMLSS in clinical research. Statistical Methods in Medical Research, 29(11):3278–3294.

Warton, D. I., Thibaut, L., and Wang, Y. A. (2017). The PIT-trap—a “model-free” bootstrap procedure for inference about regression models with discrete, multivariate responses. PLoS ONE, 12(7):e0181790.

Werft, W. and Benner, A. (2010). glmperm: A permutation of regressor residuals test for inference in generalized linear models. The R Journal, 2(1):39–43.

Whelan, R. (2010). Effective analysis of reaction time data. The Psychological Record, 58(3):475–482.

Winkler, A. M., Ridgway, G. R., Webster, M. A., Smith, S. M., and Nichols, T. E. (2014). Permutation inference for the general linear model. NeuroImage, 92:381–397.

Woo, C.-W., Krishnan, A., and Wager, T. D. (2014). Cluster-extent based thresholding in fMRI analyses: Pitfalls and recommendations. NeuroImage, 91:412–419.

