## Supplementary Material for "gamlssTFCE: Tailored distributional regression of spatially-interdependent electrophysiological measures"

### A short tutorial on the `gamlssTFCE` package

In this section, we present the minimal R code necessary to install the `gamlssTFCE` package and to obtain the family-wise error-controlled $p$-values for an effect of interest, following the pipeline described in Algorithm 1 of the main text. The example uses a simulated dataset with 128 electrodes, so it can be reproduced on a personal computer by researchers who are not familiar with the GAMLSS framework.

#### Installation

The package is installed from GitHub, which may be written as

```
install.packages("devtools")
devtools::install_github("GabrielRPalma/gamlssTFCE")
library(gamlssTFCE)
```

It is important to note that the package contains C++ code, so installing it requires a compiler, i.e., Rtools on Windows and the Xcode command line tools on macOS. The remaining dependencies, including the `gamlss` package, are installed automatically.

#### Data format

The package requires the data in the long format, i.e., one row per subject and electrode, with (i) a `subject` column, (ii) an integer `electrode` column, (iii) the response variable, and (iv) one column per covariate of the design vector $\boldsymbol{x}_i$, whose values must be the same in every row of a subject. To illustrate the method, we simulated the peak amplitude of $n = 100$ subjects at the $N = 128$ electrodes of the BioSemi montage from the normal distribution, with a strong group effect ($\delta = 2.4$) at the first 32 electrodes (A1 to A32), which form a single cluster of neighbouring electrodes over the posterior region of the scalp. This may be written as

```
sim <- simulate_scalp_dataset(n_subjects = 100,
                              n_electrodes = 128,
                              n_signal = 32, family = "NO",
                              delta = 2.4, seed = 1)
head(sim$data, 3)
#>            y group sex      age subject electrode
```

```
#> 1 -0.0943789     0   1 2.512678       1         1
#> 2  0.8130187     0   0 3.140848       2         1
#> 3  4.4066250     1   0 2.093899       3         1
```

#### Running the pipeline

The complete pipeline is carried out by a single function, `run_gamlss_tfce()`, in which we define the response variable, the covariates of the model, the effect of interest, the set of candidate distributions $\mathbb{F}$ and the spatial relationships between electrodes:

```
res <- run_gamlss_tfce(
  data           = sim$data,
  response       = "y",                  # response variable
  formula_rhs    = "group + sex + age",  # model covariates
  effect         = "group",              # effect of interest
  families       = "real",               # candidate set
  electrode_file = "biosemi128_eeglab.ced",
  cfg            = tfce_config(list(n_permutations = 1000,
                                    n_cores = 8)))
```

The electrode coordinates are provided as an EEGLAB `.ced` file (Delorme and Makeig, 2004), from which the package builds the graph $\mathcal{G}$ using the neighbourhood radius $r$. Here `families = "real"` selects the set $\mathbb{F}^{\mathbb{R}}$ of Eq. 2 (NO, LO and TF), and `families = "positive"` selects $\mathbb{F}^{+}$ (GA, IGAMMA, IG and LOGNO) for strictly positive responses, such as peak latency. Also, a vector of distributions available in GAMLSS, e.g., `c("NO", "TF")`, can be used. The function `tfce_config()` contains the remaining parameters of the method, whose default values are those of the main text ($r = 40$ mm, $E = 0.5$, $H = 2$, $\Delta t = 0.1$, $\alpha = 0.05$ and the Smith permutation method), with $B = 1000$ permutations, whereas $B = 4000$ was used in the simulation study of the main text. The Freedman–Lane and label permutation methods are obtained by setting the argument `permutation_method` to, respectively, `"freedman_lane"` and `"labels"`. With eight cores, this example required less than one minute on a personal computer.

#### Results

The object returned by `run_gamlss_tfce()` contains every quantity of Algorithm 1 for each electrode:

```r
res$family_per_electrode  # selected distribution (Eq. 3)
res$observed_lrt          # LRT statistic (Eq. 4)
res$observed_tfce         # TFCE-enhanced statistic (Eq. 7)
res$null_max_tfce         # null distribution (Eq. 11)
res$pvalues               # FWER-corrected p-values (Eq. 12)

table(res$family_per_electrode)
#> LO NO
#> 47 81

table(truth = sim$truth, significant = res$significant)
#>        significant
#> truth   FALSE TRUE
#>   FALSE    96    0
#>   TRUE      0   32
```

In this example, the 32 electrodes with a true group effect were declared significant, and no false positive occurred at the 96 remaining electrodes. Also, the normal and logistic distributions were selected at, respectively, 81 and 47 electrodes, which agrees with the misclassifications between these two distributions of similar shape reported in the main text. Finally, the corrected $p$-values can be visualised on the scalp using

```r
positions <- parse_electrode_positions("biosemi128_eeglab.ced")
plot_gamlss_topoplot(positions, tfce = res)
```

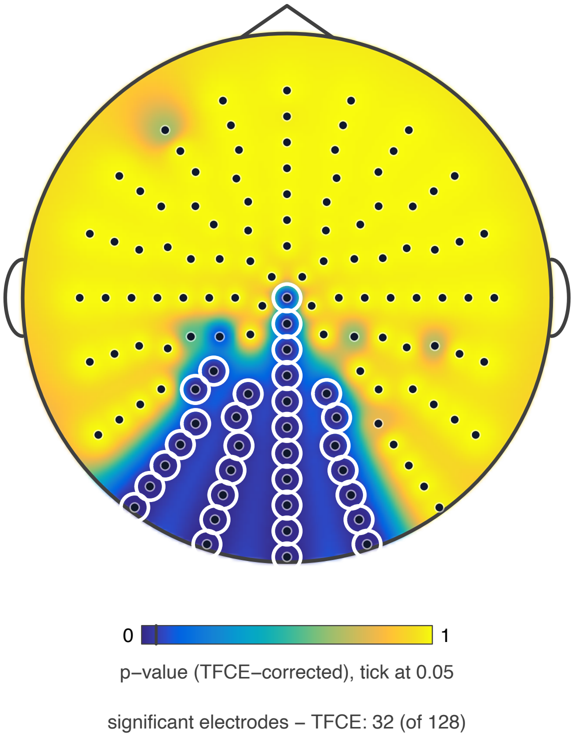


Figure 9: FWER-corrected $p$-values obtained with `gamlssTFCE` for the group effect in the tutorial example ($n = 100$ subjects, $N = 128$ electrodes, strong effect at electrodes A1 to A32). The electrodes declared significant at $\alpha = 0.05$ are circled.

Figure 9 shows the resulting map, in which the significant electrodes are circled and coincide with the simulated cluster. The documentation of every function, including the hierarchical testing of interactions and main effects with `run_hierarchical_tfce()`, is available at `https://github.com/GabrielRPalma/gamlssTFCE`.

### Additional benchmark information

Table S1 presents the complete spatial detection performance of `gamlssTFCE` for every scenario of Part II, and Tables S2–S5 present the complete results of the benchmark for each response variable and spatial pattern.

Table S1: Spatial effect detection average performance and standard deviation (in parentheses) over 100 replicates for 50, 100 and 200 subjects. The power and the MCC are not defined for the null configuration, where no electrode has a true effect.

| **Response** | **Pattern** | **Effect** | **Subjects** | **Power** | **Specificity** | **FWER** | **MCC** |
| --- | --- | --- | --- | --- | --- | --- | --- |
| Peak amplitude | Large cluster | Null | 50 | — | 0.999 (0.003) | 0.08 | — |
| | | | 100 | — | 1.000 (0.002) | 0.05 | — |
| | | | 200 | — | 0.999 (0.002) | 0.10 | — |
| | | Weak | 50 | 0.116 (0.082) | 0.999 (0.003) | 0.08 | 0.271 (0.115) |
| | | | 100 | 0.561 (0.107) | 0.998 (0.004) | 0.16 | 0.688 (0.079) |
| | | | 200 | 0.937 (0.044) | 0.998 (0.004) | 0.19 | 0.953 (0.031) |
| | | Moderate | 50 | 0.985 (0.023) | 0.998 (0.004) | 0.16 | 0.986 (0.017) |
| | | | 100 | 1.000 (0.000) | 0.997 (0.006) | 0.23 | 0.995 (0.010) |
| | | | 200 | 1.000 (0.000) | 0.998 (0.004) | 0.17 | 0.997 (0.008) |
| | | Strong | 50 | 1.000 (0.000) | 0.998 (0.005) | 0.20 | 0.996 (0.008) |
| | | | 100 | 1.000 (0.000) | 0.998 (0.004) | 0.17 | 0.997 (0.007) |
| | | | 200 | 1.000 (0.000) | 0.998 (0.004) | 0.17 | 0.997 (0.007) |
| | Small patches | Null | 50 | — | 0.999 (0.003) | 0.08 | — |
| | | | 100 | — | 1.000 (0.002) | 0.05 | — |
| | | | 200 | — | 0.999 (0.002) | 0.10 | — |
| | | Weak | 50 | 0.059 (0.077) | 1.000 (0.002) | 0.05 | 0.149 (0.177) |
| | | | 100 | 0.281 (0.130) | 0.999 (0.002) | 0.09 | 0.486 (0.151) |
| | | | 200 | 0.722 (0.134) | 0.999 (0.002) | 0.08 | 0.832 (0.084) |
| | | Moderate | 50 | 0.895 (0.107) | 0.999 (0.002) | 0.07 | 0.937 (0.062) |
| | | | 100 | 1.000 (0.000) | 0.998 (0.004) | 0.18 | 0.990 (0.023) |
| | | | 200 | 1.000 (0.000) | 0.999 (0.002) | 0.09 | 0.995 (0.015) |
| | | Strong | 50 | 1.000 (0.000) | 0.999 (0.003) | 0.10 | 0.994 (0.017) |
| | | | 100 | 1.000 (0.000) | 0.999 (0.003) | 0.10 | 0.994 (0.017) |
| | | | 200 | 1.000 (0.000) | 0.999 (0.002) | 0.06 | 0.997 (0.014) |
| Peak latency | Large cluster | Null | 50 | — | 0.999 (0.003) | 0.09 | — |
| | | | 100 | — | 0.999 (0.002) | 0.07 | — |
| | | | 200 | — | 1.000 (0.002) | 0.05 | — |
| | | Weak | 50 | 0.107 (0.069) | 0.999 (0.002) | 0.05 | 0.263 (0.102) |
| | | | 100 | 0.528 (0.101) | 1.000 (0.002) | 0.04 | 0.667 (0.076) |
| | | | 200 | 0.919 (0.051) | 0.998 (0.005) | 0.20 | 0.940 (0.036) |
| | | Moderate | 50 | 0.976 (0.026) | 0.998 (0.004) | 0.13 | 0.981 (0.020) |
| | | | 100 | 1.000 (0.003) | 0.999 (0.004) | 0.08 | 0.998 (0.007) |
| | | | 200 | 1.000 (0.000) | 0.999 (0.003) | 0.07 | 0.999 (0.005) |
| | | Strong | 50 | 1.000 (0.000) | 0.999 (0.004) | 0.12 | 0.997 (0.007) |
| | | | 100 | 1.000 (0.000) | 0.998 (0.005) | 0.15 | 0.997 (0.009) |
| | | | 200 | 1.000 (0.000) | 0.999 (0.003) | 0.08 | 0.998 (0.006) |
| | Small patches | Null | 50 | — | 0.999 (0.003) | 0.09 | — |
| | | | 100 | — | 0.999 (0.002) | 0.07 | — |
| | | | 200 | — | 1.000 (0.002) | 0.05 | — |
| | | Weak | 50 | 0.056 (0.078) | 0.999 (0.002) | 0.07 | 0.139 (0.178) |
| | | | 100 | 0.233 (0.139) | 0.999 (0.002) | 0.06 | 0.433 (0.171) |
| | | | 200 | 0.704 (0.148) | 0.999 (0.003) | 0.10 | 0.819 (0.095) |
| | | Moderate | 50 | 0.861 (0.108) | 0.999 (0.002) | 0.08 | 0.917 (0.064) |
| | | | 100 | 1.000 (0.000) | 1.000 (0.002) | 0.04 | 0.998 (0.010) |
| | | | 200 | 1.000 (0.000) | 1.000 (0.002) | 0.05 | 0.997 (0.011) |
| | | Strong | 50 | 1.000 (0.000) | 0.999 (0.002) | 0.06 | 0.997 (0.012) |
| | | | 100 | 1.000 (0.000) | 0.999 (0.002) | 0.08 | 0.996 (0.014) |
| | | | 200 | 1.000 (0.000) | 1.000 (0.002) | 0.04 | 0.998 (0.010) |

Table S2: Benchmark against standard spatial inference methods for the *peak latency* response under the *large cluster* spatial pattern (average and standard deviation, in parentheses, over 100 replicates for 50, 100 and 200 subjects). Power and MCC are undefined under the null. Specificity is the true-negative rate; FWER is the proportion of replicates with at least one false positive; MCC is the Matthews correlation coefficient. Best value in each block is shown in **bold**.

| **Effect** | **Subjects** | **Method** | **Power** | **Specificity** | **FWER** | **MCC** |
|---|---|---|---|---|---|---|
| Null | 50 | `gamlssTFCE` | — | 0.999 (0.003) | 0.09 | — |
| | | Gaussian-TFCE | — | **1.000** (0.002) | 0.06 | — |
| | | Cluster-permutation | — | 0.999 (0.005) | 0.05 | — |
| | | Max-statistic | — | 0.999 (0.002) | 0.07 | — |
| | | FDR-BH | — | **1.000** (0.002) | **0.04** | — |
| | 100 | `gamlssTFCE` | — | 0.999 (0.002) | 0.07 | — |
| | | Gaussian-TFCE | — | **1.000** (0.001) | 0.03 | — |
| | | Cluster-permutation | — | 0.998 (0.007) | 0.07 | — |
| | | Max-statistic | — | **1.000** (0.002) | 0.04 | — |
| | | FDR-BH | — | **1.000** (0.001) | **0.02** | — |
| | 200 | `gamlssTFCE` | — | **1.000** (0.002) | 0.05 | — |
| | | Gaussian-TFCE | — | 0.999 (0.002) | 0.06 | — |
| | | Cluster-permutation | — | 0.997 (0.008) | 0.12 | — |
| | | Max-statistic | — | **1.000** (0.002) | **0.03** | — |
| | | FDR-BH | — | **1.000** (0.002) | **0.03** | — |
| Weak | 50 | `gamlssTFCE` | 0.107 (0.069) | 0.999 (0.002) | 0.05 | 0.263 (0.102) |
| | | Gaussian-TFCE | 0.376 (0.141) | 0.997 (0.007) | 0.24 | 0.534 (0.125) |
| | | Cluster-permutation | **0.462** (0.119) | 0.994 (0.013) | 0.34 | **0.599** (0.101) |
| | | Max-statistic | 0.033 (0.035) | **1.000** (0.002) | **0.04** | 0.115 (0.104) |
| | | FDR-BH | 0.053 (0.067) | 0.999 (0.003) | 0.06 | 0.137 (0.141) |
| | 100 | `gamlssTFCE` | 0.528 (0.101) | **1.000** (0.002) | 0.04 | 0.667 (0.076) |
| | | Gaussian-TFCE | 0.812 (0.071) | 0.995 (0.008) | 0.37 | 0.860 (0.050) |
| | | Cluster-permutation | **0.820** (0.069) | 0.994 (0.010) | 0.39 | **0.864** (0.051) |
| | | Max-statistic | 0.190 (0.075) | **1.000** (0.002) | **0.03** | 0.373 (0.082) |
| | | FDR-BH | 0.523 (0.139) | 0.993 (0.009) | 0.49 | 0.643 (0.107) |
| | 200 | `gamlssTFCE` | 0.919 (0.051) | 0.998 (0.005) | 0.20 | 0.940 (0.036) |
| | | Gaussian-TFCE | 0.983 (0.024) | 0.994 (0.009) | 0.38 | **0.977** (0.023) |
| | | Cluster-permutation | **0.984** (0.023) | 0.993 (0.010) | 0.43 | 0.976 (0.023) |
| | | Max-statistic | 0.680 (0.088) | **1.000** (0.002) | **0.04** | 0.777 (0.062) |
| | | FDR-BH | 0.942 (0.047) | 0.986 (0.012) | 0.77 | 0.935 (0.039) |
| Moderate | 50 | `gamlssTFCE` | 0.976 (0.026) | 0.998 (0.004) | 0.13 | 0.981 (0.020) |
| | | Gaussian-TFCE | 0.998 (0.007) | 0.994 (0.009) | 0.38 | **0.989** (0.015) |
| | | Cluster-permutation | **0.999** (0.006) | 0.994 (0.008) | 0.41 | **0.989** (0.015) |
| | | Max-statistic | 0.670 (0.151) | **1.000** (0.001) | **0.01** | 0.768 (0.113) |
| | | FDR-BH | 0.972 (0.033) | 0.988 (0.012) | 0.62 | 0.960 (0.031) |
| | 100 | `gamlssTFCE` | **1.000** (0.003) | 0.999 (0.004) | 0.08 | **0.998** (0.007) |
| | | Gaussian-TFCE | **1.000** (0.000) | 0.995 (0.008) | 0.32 | 0.992 (0.014) |
| | | Cluster-permutation | **1.000** (0.000) | 0.995 (0.007) | 0.35 | 0.992 (0.013) |
| | | Max-statistic | 0.997 (0.010) | **1.000** (0.002) | **0.03** | 0.997 (0.008) |
| | | FDR-BH | **1.000** (0.000) | 0.987 (0.012) | 0.71 | 0.977 (0.021) |
| | 200 | `gamlssTFCE` | **1.000** (0.000) | 0.999 (0.003) | 0.07 | 0.999 (0.005) |
| | | Gaussian-TFCE | **1.000** (0.000) | 0.995 (0.008) | 0.35 | 0.991 (0.014) |
| | | Cluster-permutation | **1.000** (0.000) | 0.994 (0.008) | 0.39 | 0.990 (0.015) |
| | | Max-statistic | **1.000** (0.000) | **1.000** (0.001) | **0.01** | **1.000** (0.002) |
| | | FDR-BH | **1.000** (0.000) | 0.986 (0.012) | 0.77 | 0.975 (0.020) |
| Strong | 50 | `gamlssTFCE` | **1.000** (0.000) | 0.999 (0.004) | 0.12 | **0.997** (0.007) |
| | | Gaussian-TFCE | **1.000** (0.000) | 0.994 (0.008) | 0.41 | 0.990 (0.014) |
| | | Cluster-permutation | **1.000** (0.000) | 0.994 (0.008) | 0.42 | 0.989 (0.015) |
| | | Max-statistic | 0.920 (0.097) | **1.000** (0.002) | **0.04** | 0.944 (0.069) |
| | | FDR-BH | 0.998 (0.008) | 0.987 (0.012) | 0.68 | 0.975 (0.022) |
| | 100 | `gamlssTFCE` | **1.000** (0.000) | 0.998 (0.005) | 0.15 | 0.997 (0.009) |
| | | Gaussian-TFCE | **1.000** (0.000) | 0.994 (0.008) | 0.45 | 0.989 (0.014) |
| | | Cluster-permutation | **1.000** (0.000) | 0.994 (0.009) | 0.45 | 0.989 (0.015) |
| | | Max-statistic | **1.000** (0.000) | **0.999** (0.002) | **0.05** | **0.999** (0.004) |
| | | FDR-BH | **1.000** (0.000) | 0.987 (0.012) | 0.70 | 0.977 (0.020) |
| | 200 | `gamlssTFCE` | **1.000** (0.000) | 0.999 (0.003) | 0.08 | 0.998 (0.006) |
| | | Gaussian-TFCE | **1.000** (0.000) | 0.994 (0.009) | 0.40 | 0.990 (0.016) |
| | | Cluster-permutation | **1.000** (0.000) | 0.992 (0.010) | 0.50 | 0.987 (0.017) |
| | | Max-statistic | **1.000** (0.000) | **1.000** (0.002) | **0.03** | **0.999** (0.003) |
| | | FDR-BH | **1.000** (0.000) | 0.985 (0.013) | 0.71 | 0.974 (0.023) |

Table S3: Benchmark against standard spatial inference methods for the *peak amplitude* response under the *large cluster* spatial pattern (average and standard deviation, in parentheses, over 100 replicates for 50, 100 and 200 subjects). Power and MCC are undefined under the null. Specificity is the true-negative rate; FWER is the proportion of replicates with at least one false positive; MCC is the Matthews correlation coefficient. Best value in each block is shown in **bold**.

| Effect | Subjects | Method | Power | Specificity | FWER | MCC |
|---|---|---|---|---|---|---|
| Null | 50 | `gamlssTFCE` | — | **0.999** (0.003) | 0.08 | — |
| | | Gaussian-TFCE | — | **0.999** (0.002) | 0.06 | — |
| | | Cluster-permutation | — | **0.999** (0.006) | **0.05** | — |
| | | Max-statistic | — | **0.999** (0.003) | 0.08 | — |
| | | FDR-BH | — | **0.999** (0.002) | 0.07 | — |
| | 100 | `gamlssTFCE` | — | **1.000** (0.002) | 0.05 | — |
| | | Gaussian-TFCE | — | **1.000** (0.002) | 0.05 | — |
| | | Cluster-permutation | — | **1.000** (0.003) | **0.02** | — |
| | | Max-statistic | — | **1.000** (0.002) | 0.04 | — |
| | | FDR-BH | — | **1.000** (0.002) | 0.04 | — |
| | 200 | `gamlssTFCE` | — | **0.999** (0.002) | 0.10 | — |
| | | Gaussian-TFCE | — | **0.999** (0.002) | **0.07** | — |
| | | Cluster-permutation | — | 0.998 (0.006) | **0.07** | — |
| | | Max-statistic | — | **0.999** (0.002) | **0.07** | — |
| | | FDR-BH | — | **0.999** (0.002) | **0.07** | — |
| Weak | 50 | `gamlssTFCE` | 0.116 (0.082) | 0.999 (0.003) | 0.08 | 0.271 (0.115) |
| | | Gaussian-TFCE | 0.390 (0.134) | 0.998 (0.005) | 0.18 | 0.550 (0.112) |
| | | Cluster-permutation | **0.530** (0.112) | 0.993 (0.012) | 0.39 | **0.652** (0.090) |
| | | Max-statistic | 0.049 (0.037) | **1.000** (0.002) | **0.03** | 0.166 (0.094) |
| | | FDR-BH | 0.153 (0.109) | 0.996 (0.007) | 0.26 | 0.295 (0.148) |
| | 100 | `gamlssTFCE` | 0.561 (0.107) | 0.998 (0.004) | 0.16 | 0.688 (0.079) |
| | | Gaussian-TFCE | 0.800 (0.069) | 0.996 (0.006) | 0.31 | 0.855 (0.048) |
| | | Cluster-permutation | **0.840** (0.060) | 0.996 (0.007) | 0.33 | **0.881** (0.043) |
| | | Max-statistic | 0.265 (0.074) | **0.999** (0.003) | **0.07** | 0.450 (0.069) |
| | | FDR-BH | 0.617 (0.105) | 0.990 (0.010) | 0.59 | 0.710 (0.080) |
| | 200 | `gamlssTFCE` | 0.937 (0.044) | 0.998 (0.004) | 0.19 | 0.953 (0.031) |
| | | Gaussian-TFCE | 0.985 (0.022) | 0.995 (0.007) | 0.39 | **0.980** (0.020) |
| | | Cluster-permutation | **0.988** (0.019) | 0.993 (0.010) | 0.42 | **0.980** (0.023) |
| | | Max-statistic | 0.734 (0.079) | **1.000** (0.002) | **0.03** | 0.816 (0.056) |
| | | FDR-BH | 0.956 (0.040) | 0.988 (0.011) | 0.71 | 0.948 (0.033) |
| Moderate | 50 | `gamlssTFCE` | 0.985 (0.023) | 0.998 (0.004) | 0.16 | 0.986 (0.017) |
| | | Gaussian-TFCE | 0.998 (0.008) | 0.996 (0.007) | 0.27 | **0.992** (0.012) |
| | | Cluster-permutation | **0.999** (0.006) | 0.995 (0.009) | 0.35 | 0.990 (0.016) |
| | | Max-statistic | 0.915 (0.054) | **0.999** (0.002) | **0.05** | 0.941 (0.037) |
| | | FDR-BH | 0.995 (0.011) | 0.986 (0.012) | 0.73 | 0.972 (0.022) |
| | 100 | `gamlssTFCE` | **1.000** (0.000) | 0.997 (0.006) | 0.23 | 0.995 (0.010) |
| | | Gaussian-TFCE | **1.000** (0.000) | 0.995 (0.008) | 0.33 | 0.992 (0.013) |
| | | Cluster-permutation | **1.000** (0.000) | 0.994 (0.008) | 0.40 | 0.990 (0.014) |
| | | Max-statistic | **1.000** (0.000) | **0.999** (0.003) | **0.07** | **0.998** (0.006) |
| | | FDR-BH | **1.000** (0.000) | 0.984 (0.013) | 0.81 | 0.972 (0.022) |
| | 200 | `gamlssTFCE` | **1.000** (0.000) | 0.998 (0.004) | 0.17 | 0.997 (0.008) |
| | | Gaussian-TFCE | **1.000** (0.000) | 0.995 (0.007) | 0.39 | 0.991 (0.012) |
| | | Cluster-permutation | **1.000** (0.000) | 0.993 (0.008) | 0.48 | 0.988 (0.015) |
| | | Max-statistic | **1.000** (0.000) | **1.000** (0.002) | **0.03** | **0.999** (0.003) |
| | | FDR-BH | **1.000** (0.000) | 0.986 (0.014) | 0.66 | 0.976 (0.024) |
| Strong | 50 | `gamlssTFCE` | **1.000** (0.000) | 0.998 (0.005) | 0.20 | 0.996 (0.008) |
| | | Gaussian-TFCE | **1.000** (0.000) | 0.997 (0.006) | 0.22 | 0.995 (0.010) |
| | | Cluster-permutation | **1.000** (0.000) | 0.994 (0.008) | 0.38 | 0.990 (0.015) |
| | | Max-statistic | **1.000** (0.000) | **1.000** (0.002) | **0.03** | **0.999** (0.003) |
| | | FDR-BH | **1.000** (0.000) | 0.986 (0.014) | 0.73 | 0.975 (0.023) |
| | 100 | `gamlssTFCE` | **1.000** (0.000) | 0.998 (0.004) | 0.17 | 0.997 (0.007) |
| | | Gaussian-TFCE | **1.000** (0.000) | 0.996 (0.006) | 0.31 | 0.993 (0.010) |
| | | Cluster-permutation | **1.000** (0.000) | 0.994 (0.007) | 0.41 | 0.990 (0.013) |
| | | Max-statistic | **1.000** (0.000) | **0.999** (0.003) | **0.05** | **0.999** (0.005) |
| | | FDR-BH | **1.000** (0.000) | 0.984 (0.014) | 0.76 | 0.971 (0.024) |
| | 200 | `gamlssTFCE` | **1.000** (0.000) | 0.998 (0.004) | 0.17 | 0.997 (0.007) |
| | | Gaussian-TFCE | **1.000** (0.000) | 0.995 (0.008) | 0.34 | 0.992 (0.013) |
| | | Cluster-permutation | **1.000** (0.000) | 0.994 (0.009) | 0.42 | 0.989 (0.015) |
| | | Max-statistic | **1.000** (0.000) | **1.000** (0.002) | **0.03** | **0.999** (0.003) |
| | | FDR-BH | **1.000** (0.000) | 0.985 (0.012) | 0.81 | 0.973 (0.020) |

Table S4: Benchmark against standard spatial inference methods for the *peak latency* response under the *small patches* spatial pattern (average and standard deviation, in parentheses, over 100 replicates for 50, 100 and 200 subjects). Power and MCC are undefined under the null. Specificity is the true-negative rate; FWER is the proportion of replicates with at least one false positive; MCC is the Matthews correlation coefficient. Best value in each block is shown in **bold**.

| Effect | Subjects | Method | Power | Specificity | FWER | MCC |
|---|---|---|---|---|---|---|
| Null | 50 | `gamlssTFCE` | — | 0.999 (0.003) | 0.09 | — |
| | | Gaussian-TFCE | — | **1.000** (0.002) | 0.06 | — |
| | | Cluster-permutation | — | 0.999 (0.005) | **0.04** | — |
| | | Max-statistic | — | 0.999 (0.002) | 0.07 | — |
| | | FDR-BH | — | **1.000** (0.002) | **0.04** | — |
| | 100 | `gamlssTFCE` | — | 0.999 (0.002) | 0.07 | — |
| | | Gaussian-TFCE | — | **1.000** (0.001) | 0.03 | — |
| | | Cluster-permutation | — | 0.998 (0.006) | 0.08 | — |
| | | Max-statistic | — | **1.000** (0.002) | 0.04 | — |
| | | FDR-BH | — | **1.000** (0.001) | **0.02** | — |
| | 200 | `gamlssTFCE` | — | **1.000** (0.002) | 0.05 | — |
| | | Gaussian-TFCE | — | 0.999 (0.002) | 0.06 | — |
| | | Cluster-permutation | — | 0.997 (0.009) | 0.11 | — |
| | | Max-statistic | — | **1.000** (0.002) | **0.03** | — |
| | | FDR-BH | — | **1.000** (0.002) | **0.03** | — |
| Weak | 50 | `gamlssTFCE` | **0.056** (0.078) | 0.999 (0.002) | 0.07 | **0.139** (0.178) |
| | | Gaussian-TFCE | 0.028 (0.051) | 0.999 (0.003) | 0.10 | 0.075 (0.138) |
| | | Cluster-permutation | 0.019 (0.051) | 0.996 (0.011) | 0.18 | 0.026 (0.082) |
| | | Max-statistic | 0.026 (0.058) | 0.999 (0.002) | 0.07 | 0.067 (0.142) |
| | | FDR-BH | 0.024 (0.068) | **1.000** (0.002) | **0.05** | 0.052 (0.138) |
| | 100 | `gamlssTFCE` | 0.233 (0.139) | **0.999** (0.002) | **0.06** | 0.433 (0.171) |
| | | Gaussian-TFCE | 0.197 (0.134) | **0.999** (0.003) | 0.08 | 0.383 (0.180) |
| | | Cluster-permutation | 0.058 (0.085) | 0.994 (0.009) | 0.40 | 0.091 (0.130) |
| | | Max-statistic | 0.194 (0.138) | **0.999** (0.002) | **0.06** | 0.377 (0.192) |
| | | FDR-BH | **0.290** (0.208) | **0.999** (0.004) | 0.11 | **0.461** (0.231) |
| | 200 | `gamlssTFCE` | 0.704 (0.148) | **0.999** (0.003) | 0.10 | 0.819 (0.095) |
| | | Gaussian-TFCE | 0.674 (0.152) | **0.999** (0.003) | 0.11 | 0.799 (0.099) |
| | | Cluster-permutation | 0.115 (0.124) | 0.990 (0.012) | 0.58 | 0.159 (0.153) |
| | | Max-statistic | 0.681 (0.150) | **0.999** (0.002) | **0.06** | 0.806 (0.097) |
| | | FDR-BH | **0.861** (0.122) | 0.995 (0.008) | 0.37 | **0.892** (0.080) |
| Moderate | 50 | `gamlssTFCE` | 0.861 (0.108) | 0.999 (0.002) | 0.08 | **0.917** (0.064) |
| | | Gaussian-TFCE | 0.691 (0.144) | **1.000** (0.002) | 0.03 | 0.814 (0.097) |
| | | Cluster-permutation | 0.110 (0.127) | 0.991 (0.009) | 0.59 | 0.163 (0.157) |
| | | Max-statistic | 0.667 (0.177) | **1.000** (0.001) | **0.01** | 0.797 (0.122) |
| | | FDR-BH | **0.879** (0.122) | 0.998 (0.004) | 0.26 | 0.915 (0.075) |
| | 100 | `gamlssTFCE` | **1.000** (0.000) | **1.000** (0.002) | 0.04 | **0.998** (0.010) |
| | | Gaussian-TFCE | 0.997 (0.017) | 0.999 (0.003) | 0.07 | 0.994 (0.020) |
| | | Cluster-permutation | 0.257 (0.147) | 0.987 (0.010) | 0.80 | 0.360 (0.139) |
| | | Max-statistic | 0.997 (0.017) | **1.000** (0.001) | **0.02** | 0.997 (0.012) |
| | | FDR-BH | **1.000** (0.000) | 0.996 (0.006) | 0.36 | 0.977 (0.034) |
| | 200 | `gamlssTFCE` | **1.000** (0.000) | **1.000** (0.002) | 0.05 | 0.997 (0.011) |
| | | Gaussian-TFCE | **1.000** (0.000) | 0.999 (0.003) | 0.07 | 0.996 (0.015) |
| | | Cluster-permutation | 0.951 (0.073) | 0.985 (0.012) | 0.79 | 0.889 (0.073) |
| | | Max-statistic | **1.000** (0.000) | **1.000** (0.002) | **0.04** | **0.998** (0.010) |
| | | FDR-BH | **1.000** (0.000) | 0.997 (0.006) | 0.31 | 0.980 (0.032) |
| Strong | 50 | `gamlssTFCE` | **1.000** (0.000) | 0.999 (0.002) | 0.06 | **0.997** (0.012) |
| | | Gaussian-TFCE | 0.942 (0.071) | 0.999 (0.003) | 0.09 | 0.962 (0.047) |
| | | Cluster-permutation | 0.177 (0.139) | 0.989 (0.012) | 0.67 | 0.263 (0.158) |
| | | Max-statistic | 0.917 (0.113) | **1.000** (0.001) | **0.02** | 0.951 (0.069) |
| | | FDR-BH | 0.985 (0.052) | 0.997 (0.005) | 0.34 | 0.971 (0.043) |
| | 100 | `gamlssTFCE` | **1.000** (0.000) | 0.999 (0.002) | 0.08 | 0.996 (0.014) |
| | | Gaussian-TFCE | **1.000** (0.000) | 0.999 (0.002) | 0.09 | 0.995 (0.015) |
| | | Cluster-permutation | 0.637 (0.169) | 0.988 (0.009) | 0.78 | 0.702 (0.120) |
| | | Max-statistic | **1.000** (0.000) | **1.000** (0.002) | **0.05** | **0.997** (0.011) |
| | | FDR-BH | **1.000** (0.000) | 0.996 (0.006) | 0.41 | 0.975 (0.032) |
| | 200 | `gamlssTFCE` | **1.000** (0.000) | **1.000** (0.002) | 0.04 | **0.998** (0.010) |
| | | Gaussian-TFCE | **1.000** (0.000) | 0.999 (0.002) | 0.09 | 0.995 (0.015) |
| | | Cluster-permutation | 0.999 (0.010) | 0.985 (0.012) | 0.77 | 0.921 (0.060) |
| | | Max-statistic | **1.000** (0.000) | **1.000** (0.001) | **0.03** | **0.998** (0.009) |
| | | FDR-BH | **1.000** (0.000) | 0.996 (0.005) | 0.43 | 0.975 (0.031) |

Table S5: Benchmark against standard spatial inference methods for the *peak amplitude* response under the *small patches* spatial pattern (average and standard deviation, in parentheses, over 100 replicates for 50, 100 and 200 subjects). Power and MCC are undefined under the null. Specificity is the true-negative rate; FWER is the proportion of replicates with at least one false positive; MCC is the Matthews correlation coefficient. Best value in each block is shown in **bold**.

| Effect | Subjects | Method | Power | Specificity | FWER | MCC |
|---|---|---|---|---|---|---|
| Null | 50 | `gamlssTFCE` | — | **0.999** (0.003) | 0.08 | — |
| | | Gaussian-TFCE | — | **0.999** (0.003) | 0.09 | — |
| | | Cluster-permutation | — | **0.999** (0.006) | **0.05** | — |
| | | Max-statistic | — | **0.999** (0.002) | 0.06 | — |
| | | FDR-BH | — | **0.999** (0.002) | 0.07 | — |
| | 100 | `gamlssTFCE` | — | **1.000** (0.002) | 0.05 | — |
| | | Gaussian-TFCE | — | **1.000** (0.001) | 0.03 | — |
| | | Cluster-permutation | — | **1.000** (0.003) | **0.02** | — |
| | | Max-statistic | — | **1.000** (0.001) | 0.03 | — |
| | | FDR-BH | — | **1.000** (0.002) | 0.04 | — |
| | 200 | `gamlssTFCE` | — | **0.999** (0.002) | 0.10 | — |
| | | Gaussian-TFCE | — | **0.999** (0.002) | **0.07** | — |
| | | Cluster-permutation | — | 0.998 (0.006) | **0.07** | — |
| | | Max-statistic | — | **0.999** (0.002) | **0.07** | — |
| | | FDR-BH | — | **0.999** (0.002) | **0.07** | — |
| Weak | 50 | `gamlssTFCE` | 0.059 (0.077) | **1.000** (0.002) | 0.05 | 0.149 (0.177) |
| | | Gaussian-TFCE | 0.063 (0.077) | **1.000** (0.001) | **0.02** | 0.162 (0.180) |
| | | Cluster-permutation | 0.026 (0.071) | 0.995 (0.010) | 0.22 | 0.033 (0.096) |
| | | Max-statistic | 0.062 (0.078) | **1.000** (0.001) | 0.03 | 0.159 (0.180) |
| | | FDR-BH | **0.091** (0.122) | 0.999 (0.003) | 0.10 | **0.185** (0.212) |
| | 100 | `gamlssTFCE` | 0.281 (0.130) | **0.999** (0.002) | 0.09 | 0.486 (0.151) |
| | | Gaussian-TFCE | 0.278 (0.134) | **0.999** (0.002) | 0.09 | 0.481 (0.160) |
| | | Cluster-permutation | 0.058 (0.090) | 0.995 (0.008) | 0.38 | 0.092 (0.137) |
| | | Max-statistic | 0.275 (0.127) | **0.999** (0.002) | **0.06** | 0.482 (0.155) |
| | | FDR-BH | **0.443** (0.172) | 0.998 (0.004) | 0.21 | **0.619** (0.153) |
| | 200 | `gamlssTFCE` | 0.722 (0.134) | 0.999 (0.002) | 0.08 | 0.832 (0.084) |
| | | Gaussian-TFCE | 0.726 (0.135) | 0.999 (0.002) | 0.08 | 0.834 (0.085) |
| | | Cluster-permutation | 0.128 (0.116) | 0.989 (0.011) | 0.65 | 0.189 (0.150) |
| | | Max-statistic | 0.724 (0.132) | **1.000** (0.002) | **0.04** | 0.836 (0.084) |
| | | FDR-BH | **0.887** (0.106) | 0.996 (0.006) | 0.36 | **0.913** (0.067) |
| Moderate | 50 | `gamlssTFCE` | 0.895 (0.107) | 0.999 (0.002) | 0.07 | 0.937 (0.062) |
| | | Gaussian-TFCE | 0.914 (0.096) | 0.999 (0.003) | 0.07 | 0.947 (0.056) |
| | | Cluster-permutation | 0.247 (0.140) | 0.986 (0.013) | 0.75 | 0.348 (0.139) |
| | | Max-statistic | 0.914 (0.096) | **1.000** (0.002) | **0.04** | 0.949 (0.055) |
| | | FDR-BH | **0.982** (0.048) | 0.996 (0.007) | 0.34 | **0.967** (0.043) |
| | 100 | `gamlssTFCE` | **1.000** (0.000) | 0.998 (0.004) | 0.18 | 0.990 (0.023) |
| | | Gaussian-TFCE | **1.000** (0.000) | 0.998 (0.004) | 0.17 | 0.990 (0.023) |
| | | Cluster-permutation | 0.811 (0.114) | 0.986 (0.013) | 0.74 | 0.812 (0.083) |
| | | Max-statistic | **1.000** (0.000) | **0.999** (0.002) | **0.06** | **0.997** (0.014) |
| | | FDR-BH | **1.000** (0.000) | 0.994 (0.008) | 0.44 | 0.969 (0.042) |
| | 200 | `gamlssTFCE` | **1.000** (0.000) | **0.999** (0.002) | 0.09 | 0.995 (0.015) |
| | | Gaussian-TFCE | **1.000** (0.000) | **0.999** (0.003) | 0.13 | 0.993 (0.019) |
| | | Cluster-permutation | **1.000** (0.000) | 0.983 (0.014) | 0.84 | 0.914 (0.066) |
| | | Max-statistic | **1.000** (0.000) | **0.999** (0.002) | **0.07** | **0.996** (0.013) |
| | | FDR-BH | **1.000** (0.000) | 0.995 (0.007) | 0.42 | 0.973 (0.036) |
| Strong | 50 | `gamlssTFCE` | **1.000** (0.000) | **0.999** (0.003) | 0.10 | 0.994 (0.017) |
| | | Gaussian-TFCE | **1.000** (0.000) | **0.999** (0.003) | 0.10 | 0.994 (0.019) |
| | | Cluster-permutation | 0.918 (0.097) | 0.986 (0.014) | 0.74 | 0.878 (0.083) |
| | | Max-statistic | **1.000** (0.000) | **0.999** (0.002) | **0.06** | **0.997** (0.012) |
| | | FDR-BH | **1.000** (0.000) | 0.995 (0.006) | 0.43 | 0.973 (0.034) |
| | 100 | `gamlssTFCE` | **1.000** (0.000) | 0.999 (0.003) | 0.10 | 0.994 (0.017) |
| | | Gaussian-TFCE | **1.000** (0.000) | 0.999 (0.003) | 0.08 | 0.995 (0.019) |
| | | Cluster-permutation | **1.000** (0.000) | 0.986 (0.012) | 0.76 | 0.925 (0.059) |
| | | Max-statistic | **1.000** (0.000) | **1.000** (0.002) | **0.04** | **0.998** (0.013) |
| | | FDR-BH | **1.000** (0.000) | 0.994 (0.008) | 0.40 | 0.969 (0.044) |
| | 200 | `gamlssTFCE` | **1.000** (0.000) | 0.999 (0.002) | 0.06 | 0.997 (0.014) |
| | | Gaussian-TFCE | **1.000** (0.000) | 0.999 (0.003) | 0.09 | 0.995 (0.017) |
| | | Cluster-permutation | **1.000** (0.000) | 0.985 (0.012) | 0.81 | 0.919 (0.058) |
| | | Max-statistic | **1.000** (0.000) | **1.000** (0.001) | **0.03** | **0.998** (0.009) |
| | | FDR-BH | **1.000** (0.000) | 0.997 (0.006) | 0.28 | 0.982 (0.032) |
